# Nonlinear effects of tropical cyclones on global dengue burden

**DOI:** 10.64898/2026.12.14.26370471

**Authors:** Emma Krasovich Southworth, Alyson L. Singleton, Marissa L. Childs, Renzhi Jing, Kelsey Lyberger, Eran Bendavid, Marshall Burke, Erin A. Mordecai

## Abstract

Tropical cyclones bring damaging winds and heavy rainfall that can shape dengue transmission, yet their net effect remains unclear, with plausible pathways differing in magnitude and sign. Combining monthly dengue case data with wind and rainfall data between 1981–2022, we estimate how dengue responds to 1,204 observed cyclones across 30 countries and territories. Dengue rises with wind speed, whereas rainfall increases dengue at low levels but decreases it at high levels, with the overall effect depending on background rain conditions when a storm hits. A storm’s net effect masks heterogeneous local impacts, and we identify where and when to target storm response: dengue incidence peaked two months post-exposure and within 100 km of storm tracks, where strong winds, not rainfall, drove the added case burden.

## Introduction

Climate plays an important role in shaping the transmission and geographic distribution of many infectious diseases. Mosquito-borne diseases are particularly sensitive to changing climate conditions, including temperature and precipitation patterns (*1–8*). However, the effects of extreme weather events on mosquito-borne diseases remain less well understood. Tropical cyclones (TCs), which include hurricanes, typhoons, and cyclones, are particularly damaging extreme weather events that bring destructive winds and heavy precipitation to a region and alter environmental conditions for days, months, and even years following a storm. The combination of infrastructure damage from strong winds with rainy conditions can substantially alter mosquito habitat, change contact rates between humans and mosquitoes, and disrupt dengue control and surveillance programs, thereby affecting transmission and observed dengue incidence. Previous work examining the effect of TCs on mosquito-borne disease has found mixed results that vary in magnitude, timing, and sign, leaving both the net effect as well as the channel through which the TC effect may operate (wind, rain, or both) unclear (*9–16*).

Dengue is the fastest-growing mosquito-borne disease worldwide and is endemic throughout the tropics and subtropics, causing an estimated burden of 100–400 million infections per year (*17–20*). Female *Aedes* mosquitoes (*Ae. aegypti* and *Ae. albopictus*) transmit dengue virus through infectious bites, and dengue infection can cause debilitating illness and even death. Currently, targeted environmental management and behavioral change are key components of exposure reduction, particularly because there are no curative treatment options and prevention via vaccination remains geographically limited (*21–24*). Dengue vectors breed in both natural and artificial containers that hold water, so precipitation can fill potential breeding sites and provide highly suitable conditions for *Aedes* mosquitoes to complete their life cycle (ranging from four days to a month depending on temperature), reproduce, and begin transmitting the virus (*7*, *25–27*). Following a storm, debris from wind damage can collect rainwater, creating new breeding sites and increasing mosquito abundance (*16*, *28*). However, extreme precipitation can also flush standing water habitats where mosquito larvae develop, killing immature mosquitoes and thereby temporarily reducing mosquito abundance and transmission (*5*, *14*, *25*, *26*, *29*, *30*). Human–mosquito contact may increase through wind-driven mosquito dispersal (*15*) or from damage to infrastructure that disrupts vector control activities and displaces people from their homes, forcing some into substandard housing or into areas with different population susceptibility and exposure risk (*31–33*). On the other hand, damaged roads and buildings may also limit healthcare access, surveillance, and diagnostic capacity, leading to underreporting of cases (*32*). Given these potential mechanisms, we hypothesize that TCs have nonlinear and potentially opposing effects on dengue on a time scale of weeks to months following a storm, where rain effects operate through vector habitat filling (at low rainfall levels) or flushing (at high rainfall levels), while wind effects mainly operate through mosquito dispersal and infrastructure damage that creates new mosquito breeding habitat, increases human-mosquito contact, and reduces control measures (*9*, *10*, *13*, *15*, *16*, *30*, *34*).

Previous research has documented effects of TCs on dengue and mosquito abundance. For example, Cyclone Yaku brought extreme rainfall to a dry region of Peru, which drove a six-month dengue outbreak and accounted for ∼66% of cases post-storm (*10*). In other settings, cyclone exposure increased dengue risk or *Aedes* mosquito abundance for 1–4 months in Barbados, Brazil, Puerto Rico, China, New Zealand, and Taiwan (*11–16*, *35*), but reduced *Aedes* mosquito abundance, dampened risk, or had no effect on dengue in Canada, Taiwan, and Thailand (*9*, *13*). While the effects of TC wind on dengue have not been extensively studied (*9*, *15*), a large literature on non-cyclone related extreme precipitation shows highly context dependent effects on dengue: heavy rainfall increases risk in dry places, decreases risk in very wet places, and may increase or decrease risk in moderately wet locations (*5–8*, *30*, *34*). These findings suggest that the previously identified mixed effects of TCs may not be inconsistent across settings, but rather reflect differences in storm intensity and background conditions in which storms arrive. Existing TC studies have not characterized broader patterns that would reconcile these conflicting results, likely because they have focused on a single storm or single country context, used simplified measures of cyclone exposure, or estimated only one exposure pathway, typically cumulative rainfall rather than wind or both wind and rain together. The heterogeneity of existing findings and the lack of evidence on TC wind exposure indicate the need for a comprehensive assessment of TC impacts on dengue over time, across many contexts, and spanning the full distribution of rainfall and wind intensity, while accounting for both pathways simultaneously.

Here, we build on previous work at a broader spatial and temporal scale by combining gridded tropical cyclone wind speed and rainfall data with monthly dengue case data, covering 1,204 storms ranging in intensity across 30 dengue-endemic countries and territories spanning the Americas, Asia, and Oceania from 1981-2022 (**Fig. 1, Fig. S1-4, Table S1**). To estimate the causal impact of cyclone exposure on dengue incidence, we use a distributed lag nonlinear model with fixed effects to track how dengue responds in the months following a storm, isolating wind and rain exposure pathways from other drivers of dengue by accounting for baseline differences between exposed units (e.g., healthcare access and baseline dengue incidence), unit-specific seasonality (e.g., rainfall and dengue seasonality), and country- and territory-level shocks and trends (e.g., economic shocks or El Niño weather patterns). Our quasi-experimental approach therefore leverages tropical cyclone exposure as a natural experiment to quantify the distinct and cumulative effects of wind and rain from TCs on dengue incidence while allowing effects to be nonlinear and lagged (**SI Methods**).

**Fig 1.**
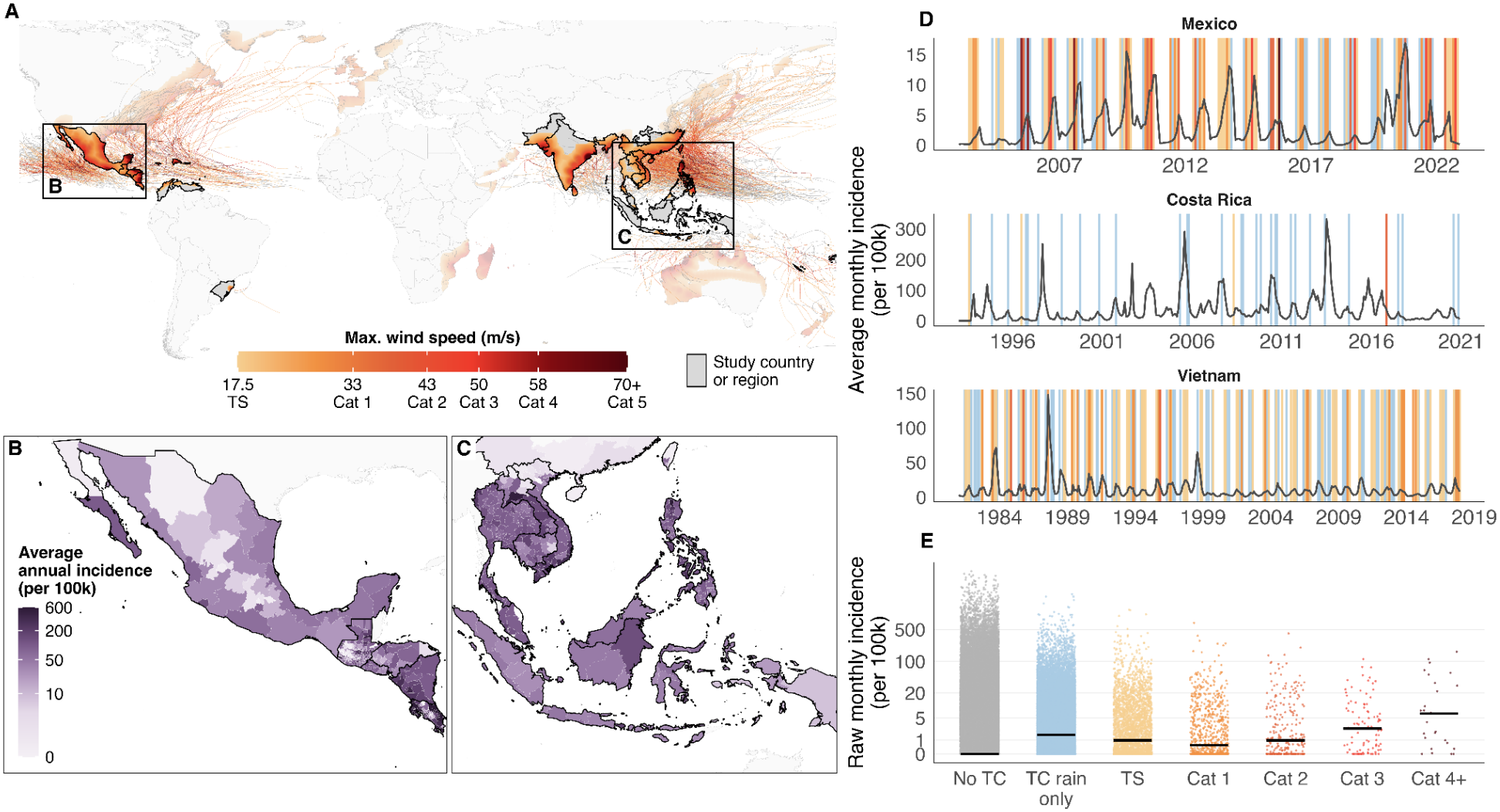
Dengue transmission levels and cyclone strength and frequency vary substantially across countries and territories. **(A)** Global tropical cyclone maximum wind speed exposure in dengue-endemic countries and territories included in our sample (1981–2022) and storm tracks that impact study countries and territories shown with the same color scale. **(B, C)** Average annual dengue incidence per 100,000 population during the study period at the subnational level. **(D)** Average monthly dengue incidence overlaid with TC exposure events (vertical lines) in selected countries and territories. Colors correspond to storm categories in **E**. **(E)** Monthly dengue incidence (raw) for each unit and month by TC category. The majority of cyclone exposures in our sample are TC-associated rain only (occurring in units neighboring a tropical cyclone that experienced rain but no wind exposure ≥17.5 m/s within the unit), tropical storms (TS), and Category 1 cyclones.

Because wind and rain co-occur during TCs, we include both exposure pathways in the same model. To capture how higher wind speeds could lead to more infrastructure damage (**Table S2**) and mosquito dispersal, we estimate a dose-response between dengue and maximum wind speed as a continuous measure. To capture how rainfall could fill and/or flush breeding sites, we estimate the relationship between dengue and total monthly rain using both storm and non-storm months, which allows the effect of TC rain to depend on the background conditions in which it arrives. We isolate a TC’s contribution to the total rainfall effect by decomposing observed rainfall into the background rain that would have fallen regardless of the TC based on climatological averages and TC rain as the anomaly from the climatological average (**Fig. 2, Fig. S5, SI Methods**). Applying our estimated relationships between dengue and wind and rain, we quantify the number of cases attributable to each storm and determine whether wind or rain was the dominant pathway driving increases or decreases (**Fig. 3A-D**). To inform storm preparedness and response in the future, we identify where impacts on dengue were largest (**Fig. S6**) and when cases peak post-storm (**Fig. S7**). Finally, we summarize across storms to showcase heterogeneity in the cyclone-attributable dengue burden within and across countries and territories (**Fig. 4)**.

**Fig 2.**
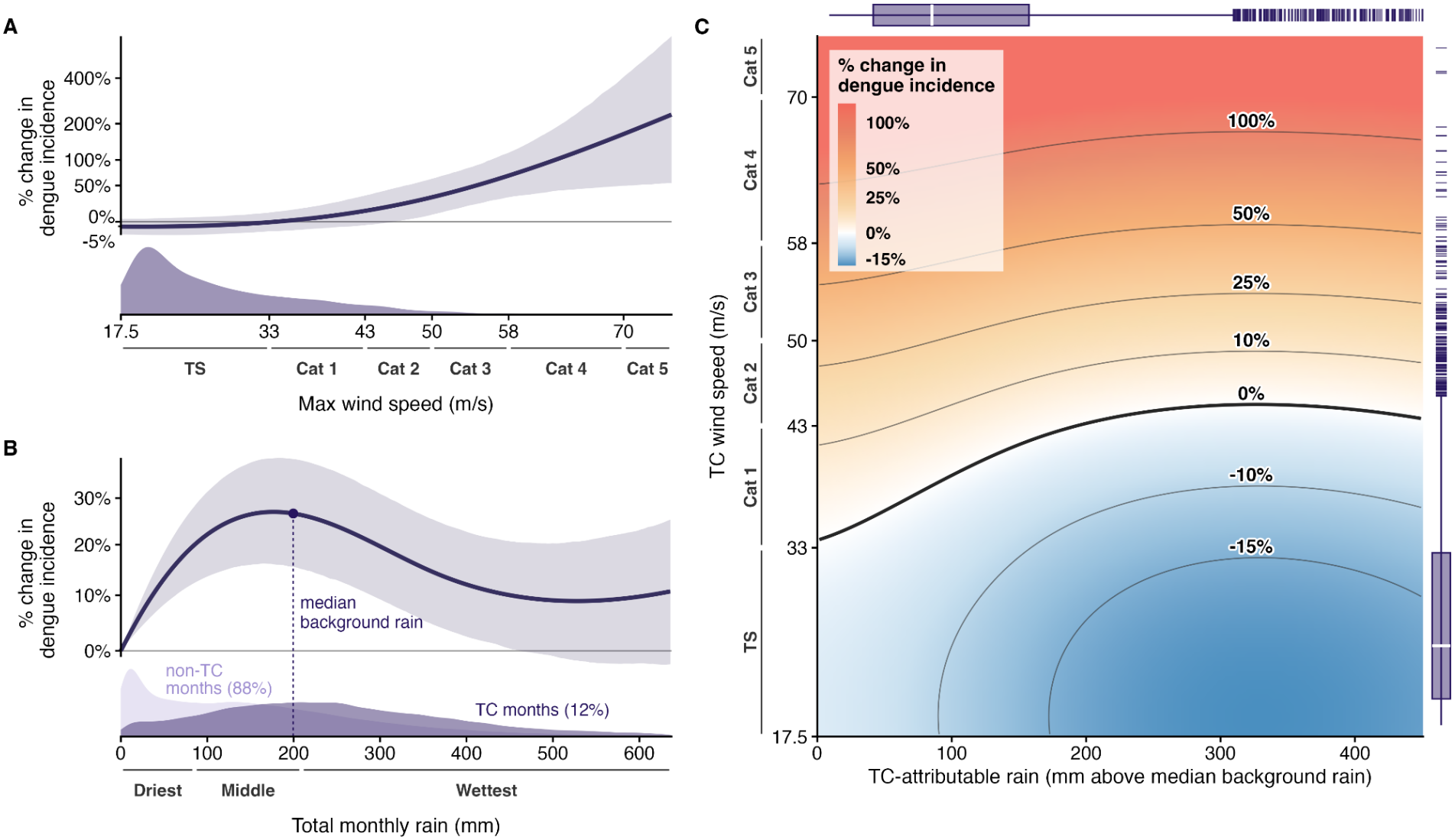
Nonlinear effects of tropical cyclone wind and rain on dengue. Lag-specific incidence rate ratios over the exposure month and following four months (lags 0–4) are averaged and converted to percent change in dengue incidence over the exposure month and subsequent four months. Main model fits are shown in purple with 95% CIs in light purple shading; density plots show observed exposure distributions (**A** and **B**). **(A)** Effect of monthly maximum TC wind speed on dengue relative to no TC wind exposure, controlling for rainfall. Dengue rises with increasing TC wind intensity. Brackets mark wind speeds that fall into Saffir-Simpson Categories. **(B)** Effect of total monthly rainfall on dengue relative to a rainless month (0 mm), controlling for TC wind exposure. Dengue peaks in the middle third of months and declines in the wettest third. Brackets mark terciles of total monthly rain in the estimation sample (driest: <85 mm, middle: 85–209 mm, wettest: >209 mm). **(C)** Predicted combined effect of TC wind and TC attributable rainfall relative to no TC exposure, at the median background rainfall of TC months (200 mm) over possible exposure combinations. Box plots show observed exposure values. For TC-attributable rain only the positive values are shown (full distribution in **Fig. S8, S10**). Net impacts on dengue depend on the combination of rain and wind that a TC delivers.

**Fig 3.**
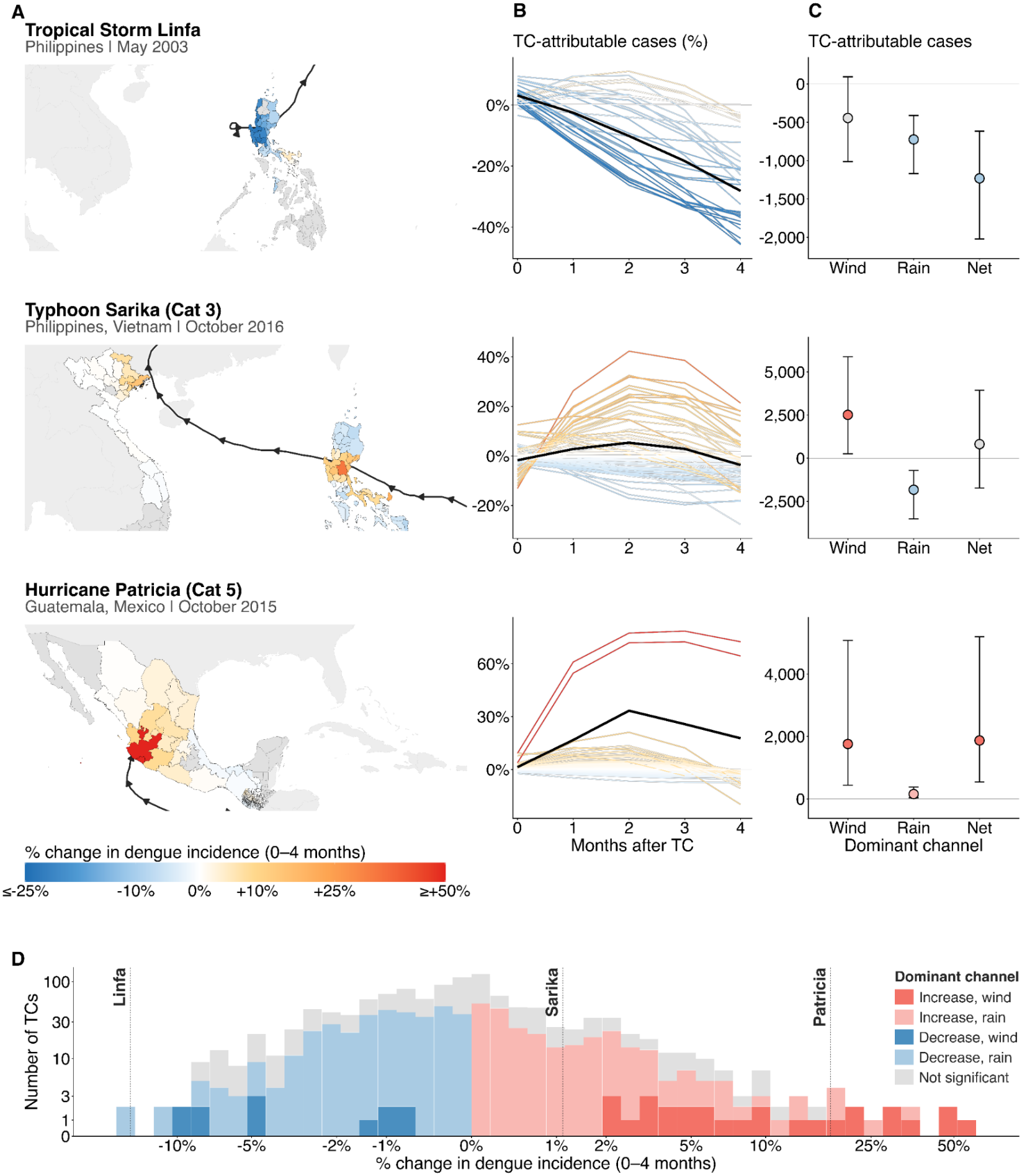
TC wind and rain drive heterogeneity in dengue impacts within and across storms. **(A)** For three example storms, the geographic variation in effects on dengue, with units colored by the percent change in dengue incidence over the 0–4 months after the storm, relative to a no-storm counterfactual. **(B)** Share of attributable cases (%) for each affected unit in each month following storm exposure, with colors matching panel A. Share is calculated as the number of TC-attributable cases divided by predicted total cases in that unit and month. Solid black lines show the net attributable share of cases for the storm across all affected units. **(C)** Storm-specific contributions from wind and rain to net dengue cases, colored by the dominant channel from **D**. Net attributable cases are the difference between predicted cases under observed exposure and the counterfactual in which that storm’s exposure is removed in exposed units calculated over 0-4 months. Wind- and rain-specific contributions are estimated by removing only the wind or rain-specific exposure and retaining the other at observed exposure values. Error bars are 95% confidence intervals obtained by resampling the model coefficients 1,000 times and recomputing each storm’s attributable cases on each draw. **(D)** Histogram showing the TC-attributable percent change in dengue incidence across all storms in our sample (*n* = 1,204) and the dominant channel that drove the net effect. Blues represent decreases, reds represent increases, and grey indicates TCs with no significant net impact on incidence. Darker shades indicate wind as the dominant channel while lighter shades indicate rain-dominated effects. The y-axis is on a pseudo-log scale so that bins with few storms remain visible.

**Fig 4.**
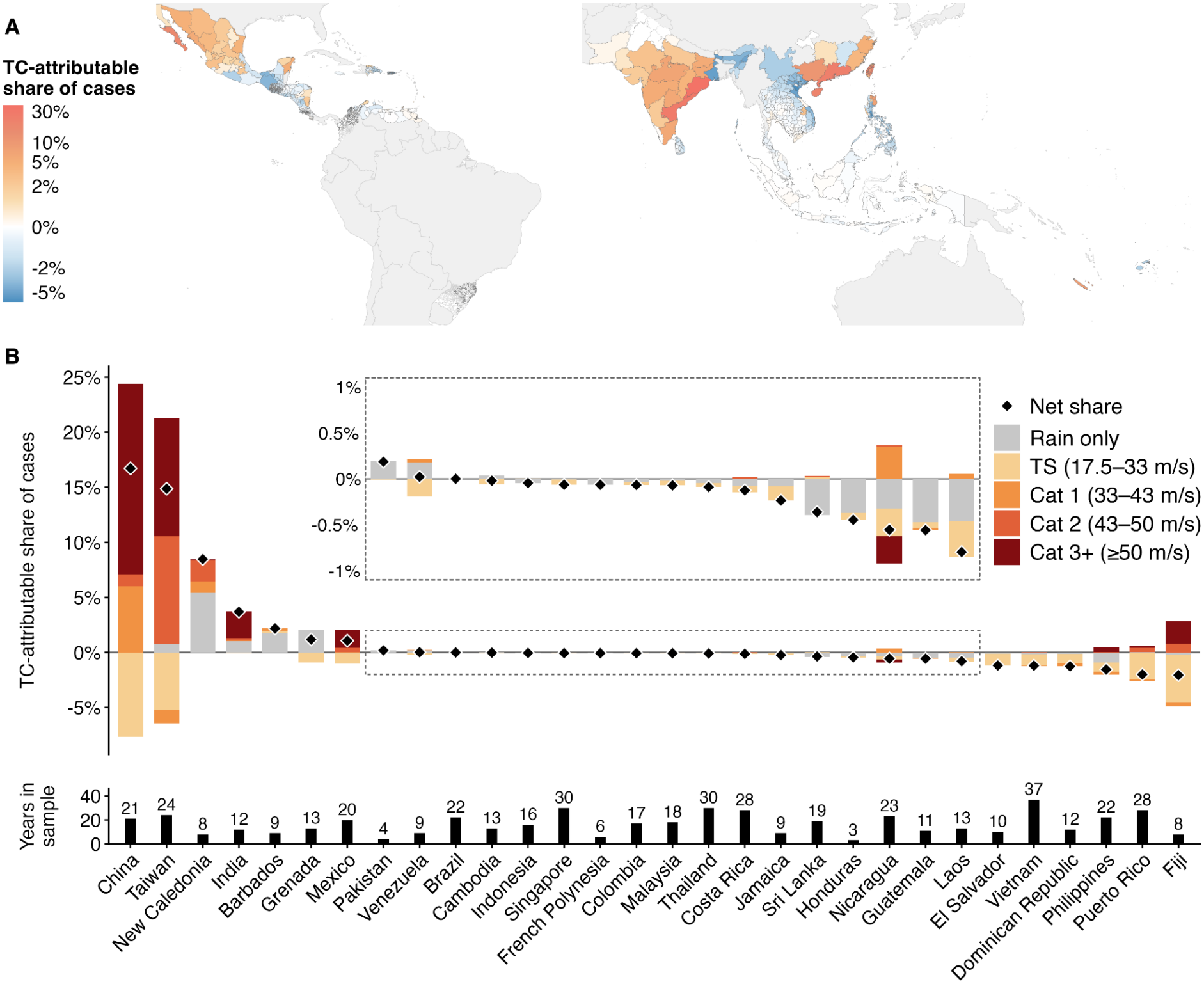
Spatial distribution of TC-attributable dengue cases. Attributable shares are the difference in predicted dengue cases with versus without each storm’s exposure (months 0–4), summed across all storms and divided by all observed reported dengue cases over the sample period. **(A)** The TC-attributable share of dengue cases varies substantially within and across countries and territories. Unit-level shares are positive where storms added cases and negative where they reduced them; in some units, TCs account for more than 25% of reported cases. Note the asymmetric color scale where increases (red) go to ≥ 30% while decreases (blue) go down to -5%. **(B)** Country- and territory-level TC-attributable shares of total dengue cases, decomposed by storm intensity. Bars stack each jurisdiction’s attributable share by the category of the maximum wind each storm brought to its units; diamonds show the net share. The inset enlarges locations with net shares near zero. The number of years contributing to each bar (years with reported dengue cases) is shown below its bar.

## Results

### Effects of cyclone exposure on dengue

#### Wind response

Following cyclone wind exposure, dengue incidence increased steeply with wind speed over the exposure month and four subsequent months (**Fig. 2A, Table S3**). Exposure to wind speeds ≥ 46 m/s (upper end of Category 2 range) significantly increased dengue incidence, rising to 97% (95% CI: 40 to 178%) increase in incidence at the median Category 4+ wind speed, while exposure to slower wind speeds had no significant effect. Though the strongest wind exposures were rare (67 of 1,204 storms reached ≥ 46 m/s), they had the greatest effects on dengue. Effects were estimated relative to a month with no TC wind exposure and holding rain constant.

#### Rainfall response

Dengue followed a hump-shaped response to total monthly rainfall, rising steeply at low precipitation amounts and then declining at moderate to high precipitation amounts (**Fig. 2B, Table S4**). Over the exposure month and four subsequent months, dengue incidence rose with total monthly rainfall peaking at 178 mm (27%; 95% CI: 16 to 39%) and declined thereafter, falling to less than half of the peak effect by 450 mm (10%; 95% CI: 0.4 to 21%). Effects were estimated relative to a month with no rainfall and holding wind constant.

Because we expected the effect of additional rainfall to depend on background precipitation (*7*, *30*) rather than on whether a TC delivered it, we modeled dengue incidence as a function of total monthly rainfall, which is comprised of both the rain that would have fallen regardless of the TC (background rain) and the rain delivered by a TC (TC-attributable rain). We then isolated the impact of TC-attributable rain on dengue to attribute cases to specific storm exposures (**Figs. 3-4**, see **SI Methods**). The amount of rain TCs typically delivered was small (median of 19 mm) but ranged widely (−83 to 839 mm) and did not vary with background rainfall (Spearman ρ = 0.02; **Fig. S8A**). The same amount of TC-attributable rain could therefore have opposite effects depending on background conditions. The majority of TCs arrived in very wet background conditions (**Fig. S8A-B**), with 84% of 1,204 storms (*n* = 1,015) falling within a location’s six wettest months, when median background monthly rainfall was 218 mm compared to 59 mm in the six driest. The largest decreases in dengue occurred when TCs brought rain that fell on months already at or beyond the 178 mm peak of the rainfall response, while the largest increases occurred when TCs delivered rain in otherwise dry months (**Fig. S8C**).

#### The joint effect: combining the wind and rain responses

Because the individual effects of rain and wind differ in magnitude and can have opposing effects on dengue, the impact of a given TC depends on the combined effect and how wet the month already was (**Fig 2C**). The magnitude of the wind effect was much greater than the precipitation effect, so for units exposed to no or low wind speeds, rainfall drove the effect, but at higher wind speeds the wind effect dominated. Under median background rainfall conditions (200 mm), exposures to wind speeds of 46 m/s or stronger (upper Category 2 and above) increased dengue regardless of how much rain a TC delivered. For Category 1 and lower Category 2 wind speeds (33-46 m/s), the two channels largely offset each other, such that the net effect was indistinguishable from zero. For tropical storm force winds (17.5-33 m/s), the rain channel dominated, and any amount of additional storm rain decreased dengue incidence.

We found that the pattern of effects under median rainfall conditions (200 mm, **Fig. 2C**) held across the observed background rain distribution (0-400 mm, 90th percentile) (**Fig. S9**). The one exception was for the net effect of tropical storm force winds (17.5 - 33 m/s), which depended on how much TC-attributable rain fell on top of background rain conditions. In the driest months (<20 mm; 7% of TC wind exposure months), tropical storm wind speeds increased dengue across almost all amounts of TC-attributable rain, but as background conditions became marginally wetter (20–50 mm; another 7%), the overall effect on dengue became negative and remained so for nearly all amounts of TC-attributable rain at wetter background rain conditions (∼80 mm; 86%). When applying our estimated relationship to the observed, storm-specific combinations of TC wind, TC-attributable rain, and background rainfall in our sample, we found the same pattern (**Fig. S10**; see **Storm-specific effects**). Both the individual effects and the joint effect of wind speed and rainfall on dengue incidence peaked two months after the storm (**Fig. S7C, SI Methods**).

We detected no significant heterogeneity in either response to the moderators we tested, which included long-run rainfall, GDP per capita, baseline dengue incidence, and TC exposure frequency (**Fig. S11; SI Methods**). The shape of the wind and rainfall response curves was generally robust to alternative model specifications (**Fig. S7**, **Fig. S12–S14; SI Methods**). Our main model treats the wind and rain responses as additive on the log scale, but when we allowed the wind response to vary with total storm-month rainfall, wind effects were larger in drier storm months (permutation p = 0.010; **Fig. S15**). However, at median storm-month rainfall the two models gave nearly identical wind responses, and storm-level attributable cases were strongly correlated between them (Spearman ρ = 0.74; **SI Methods**).

### Storm-specific effects

The net effect of a single storm on dengue masked substantial heterogeneity across exposed units due to the competing or complementary effects of TC wind and rain (**Fig. 3, Fig. S10**). We classified each storm as wind- or rain-dominated (or null) according to which exposure accounted for more attributable cases in absolute terms, thereby revealing five storm typologies.

Wind-dominated storms were rare (*n* = 40 storms, 28 increased, 12 decreased), but those that increased dengue (median 7.4%, range 1.9 to 54%) were nearly all at Category 2 strength or above. Hurricane Patricia (2015; Category 5) exemplified wind-dominated increases, where strong winds resulted in an 18% (1,871 additional cases) increase in dengue incidence concentrated in the units near storm landfall. Rain-dominated storms (*n* = 603) were most common, but often had a smaller range of effects in both directions (259 increased, 344 decreased), with decreases ranging from -16 to -0.1% (median −0.9%) and increases ranging from <0.1% to 34.8% (median 0.7%). Tropical Storm Linfa (2003) in the Philippines exemplified a rain-driven decrease, where heavy rainfall lowered incidence by 15% (−1,230 cases). The remaining 561 storms had null effects because significant increases and decreases either offset each other spatially or in magnitude of exposures (n = 409) or because effects were weak or absent (n = 152). In Typhoon Sarika (2016; Category 3), for example, wind added 2,510 cases while TC-attributable rain removed 1,830, producing a null effect that masked significant effects across units (**Fig 3**).

These storm typologies broadly reflected the different spatial extents of wind and rain exposure. TC-attributable increases in dengue cases were concentrated within 100 km of a storm track, which accounted for 63% (105,645 of 166,692) of all TC-attributable cases over our sample. Within this zone, increases were driven mainly by exposure to the strongest winds, whereas the more numerous but smaller rain-driven increases were spread across all distances (**Fig. S6; SI Methods**). On average, storms produced large increases in a few units near the track and small decreases across many units farther away, thereby explaining storms whose effects offset spatially.

### TC-attributable share of dengue cases

We calculated the share (%) of total dengue cases attributable to TCs by summing TC-attributable cases across storms and years and then dividing by all observed cases reported over the sample period in each unit (**Fig. 4A**) or country and territory (**Fig. 4B**). Across the sample, TCs accounted for a small net decrease in dengue (−0.24% of 12.3 million reported cases), and only 29% of exposed units had a net increase. Units that experienced Category 3+ winds tended to have positive shares (median 1.4%; up to 36%), whereas units whose strongest exposure was a tropical storm had small negative shares (median share of −0.2%; down to −6%). Increases in incidence were concentrated and large, with TCs accounting for 5-36% of all reported dengue cases in 37 units, mostly within Taiwan, India, mainland China, Mexico, and the Philippines (**Fig. 4A**). Large attributable shares occurred in both low- and high-incidence settings (Spearman ρ = −0.04); for example, affected units in Taiwan tended to have low incidence but large attributable shares, while units within Mexico that had the largest shares also had the highest incidence. In most other locations, net shares were small, with TC exposure accounting for ±1% of all reported dengue cases in 17 of 30 countries and territories across the sample. The largest negative shares occurred in Fiji (−2.1%), Puerto Rico (−2.0%) and the Philippines (−1.5%), all driven by rain from storms with winds below 33 m/s. These storms more often arrived when background rain was already past the peak (241 of 366 storms; median 218 mm), so TC-attributable rain reduced dengue.

## Discussion

Our results add to a growing literature documenting the impact of extreme weather on mosquito-borne disease (*1*, *36*, *37*) by providing the first global assessment of how tropical cyclones (TCs) affect dengue across storm intensities and contexts. Using four decades of data on cyclone exposure and dengue cases, we identify nonlinear effects of TCs on dengue incidence driven by competing or complementary effects of wind speed and rain. By accounting for both pathways, our results reconcile the previous conflicting and idiosyncratic estimates of TC effects on dengue, which have largely come from single-storm or single-country studies that considered wind or rainfall exposure in isolation and differed in magnitude, timing, or sign. Here, we find that dengue sharply increased at higher wind speeds, while TC-attributable rain increased dengue at low background rain levels but decreased dengue at moderate to high background rainfall levels (**Fig 2**). While rare, storms bringing the strongest and most-damaging winds increased dengue regardless of how much rain fell or was already present, while the more common, weaker wind speed storms increased dengue only when background monthly rain was low (below ∼80 mm) (**Fig 2, Fig S9-10**). Effects on dengue in individual exposed units varied widely in sign and magnitude, from −27% to 162%, consistent with previous case studies that reported increases (*10–16*, *35*) or reductions and null effects (*9*, *13*) following cyclone exposure (**Fig 4A; Fig S10**). Overall, 287 storms significantly increased dengue (adding 64,927 cases) and 356 significantly decreased dengue (reducing 81,318 cases) over the five months post-exposure (**Fig 3D**).

These heterogeneous responses suggest distinct mechanisms: rain acts mainly on mosquito breeding habitat, with effects that depend on how wet the landscape already is, while extreme wind acts through infrastructure damage that affects human exposure, mosquito habitat, public health access, and vector control. The total rain response we estimate recovers the global nonlinear rainfall–dengue relationship hypothesized by (*30*), a shape that until now had largely been pieced together from individual studies showing that dengue is highly sensitive to landscape wetness following cyclones and other heavy rain events (*6*, *7*, *10–12*). The majority of exposures in our sample were rain-only events or weaker wind speed storms in already wet places and seasons, predisposing many locations to decreases in dengue incidence. This finding provides strong support for a vector habitat flushing mechanism following cyclone exposure, where heavy rain in already wet conditions washes out mosquito larval habitat, thereby temporarily reducing mosquito abundance and subsequent cases (*30*, *34*). For the rarer storms that occurred in dry background conditions, we find large and significant rain-driven increases in dengue incidence, consistent with precipitation filling breeding habitat and supporting *Aedes* mosquito populations in locations where the landscape is not already saturated (*10*, *16*, *30*). Under moderate background conditions, the dengue response depended on the strength of wind exposure and amount of TC-attributable rain, which either opposed or complemented each other. Unlike the relationship between rainfall and dengue, limited work characterizes the effect of cyclone wind speeds on dengue, and we provide the first empirical estimates of the magnitude of this pathway’s effect on dengue. Exposure to high enough wind speeds (upper Category 2 wind speeds, ≥ 46 m/s) caused the largest dengue impacts on average. This threshold maps onto a well-established relationship between exposure to a given wind speed and the expected damage to infrastructure, which has been formalized in different ways, including the Saffir-Simpson scale (*38*), region-specific damage scales (*39*, *40*), and globally calibrated damage functions (*41*). According to the Saffir-Simpson scale, Category 1 and 2 storms cause some damage to roofs, down trees, and disrupt power; Category 3 storms cause devastating damage to well-constructed homes, destroying roofs and cutting access to electricity and water for days to weeks; and Category 4+ storms cause catastrophic damage, leaving homes uninhabitable for weeks to months and isolating residential areas due to downed trees and power lines and destroyed roads (**Table 2**; (***38***). These conditions could explain the large increases in dengue following the strongest storms by: (1) increasing human–mosquito contact due to living in damaged homes or temporary shelters that provide limited or no protection against the elements or mosquitoes (*32*); (2) increasing mosquito abundance by providing new breeding sites either from people storing drinking water in open containers or destroyed infrastructure accumulating standing water after any initial flushing (*42*); (3) increasing spatial spread of infection through *Aedes* mosquito dispersal (*15*) and/or post-storm human movement into areas with differing transmission levels (*33*); and (4) disrupting healthcare access and vector control (*32*).

Our results rely on a number of assumptions and have some limitations. Defining tropical cyclone-associated rainfall is particularly challenging compared to wind speed exposure. Here, we define TC-attributable rainfall as the anomaly relative to a climatological baseline, but alternative measures of TC rainfall could provide different attribution results. High-wind speed cyclone exposures are rare, so the upper tail of the wind response relies on very few events in limited contexts. While this may not allow for broader generalizability, a robustness analysis that removes one country at a time from our estimation sample shows that TC wind–dengue responses are largely stable (**Fig. S13**). In addition, surveillance capacity differs across places, and damaged infrastructure from storms may affect care-seeking behaviors, diagnostic capacity, and thus case reporting. We find no evidence that reporting completely stops after storms (**Fig. S16**), so the observed changes are unlikely to reflect a complete absence of surveillance. Increases in incidence from high wind speeds further suggest that damaged infrastructure alone is not limiting diagnostic capacity. However, we are unable to account for changes in reporting rates, and any disruption in the hardest-hit locations could lead us to underestimate true TC impacts, shift reported cases to later months due to reporting delays, or overestimate TC impacts if disaster response leads to increased public health surveillance. Further, a major concern in estimating impacts on infectious diseases is whether key time-varying variables, such as dengue susceptibility or serotype circulation, might mask or exacerbate the effects of extrinsic drivers. Here, we do not observe these variables directly, so we use lagged incidence and baseline incidence as proxies for susceptibility and test whether they confound or modify our estimates. When we control for lagged incidence, interact baseline incidence with the responses to allow for heterogeneous effects, or check whether future storms predict dengue conditions (a lead or placebo test), we find little evidence that dengue susceptibility confounds or modifies our estimated effects (**SI Methods**; **Figs. S11-12, S14**). However, these proxies may or may not fully capture variation in susceptibility. If invasion of a new serotype causes widespread increases in dengue, these effects would be captured in country-year fixed effects, but more localized serotype variation and its effects on the susceptible pool over time and space are not directly captured. Therefore, our estimates should be interpreted as the average effect of TCs over the dengue conditions observed in the sample, spanning 30 dengue-endemic countries and 42 years.

Our results show that only looking at a storm’s net effect can obscure its true public health costs. Within a storm, effects depend on both the background rain conditions in which a storm arrived and how intensely each place was exposed, as determined by storm strength and distance from the track. Using these characteristics, we identify where and when locations experienced large and significant increases in incidence along with which features drove those increases. Across our sample, the largest increases in incidence were concentrated within 100 km of storm tracks where wind speeds were highest, rather than where the most rain fell, and peaked two months post-exposure. Our findings point to a specific time window and set of locations for targeted intervention that could have synergies with existing approaches.

Proactive interventions such as cyclone early warning systems (EWS) are already used in many locations. In Bangladesh, an EWS was used to trigger evacuation, shelter management, and cash transfers to help families prepare for Cyclone Remal in 2024 (*43*), while improvements in accuracy and forecasting time for cyclone EWS in India enabled earlier warnings and successful evacuations that resulted in zero loss of life and minimal loss of property during Cyclone Biparjoy in 2023 (*44*). Dengue early warning systems are also well studied (*45–47*) and can be similarly triggered by climatic conditions (*48*, *49*), but they largely remain separate from cyclone EWS. Previous work describes dengue control after cyclones as largely reactive. Syndromic surveillance was rolled out after Cyclone Winston in Fiji in 2016 (*50*) and Cyclone Pam in Vanuatu in 2015 (*51*), mosquito surveillance and vector control followed Hurricane Maria in Puerto Rico in 2017 and Typhoon Haiyan in the Philippines in 2013 (*52*, *53*), and community-led removal of breeding sites was part of long-term rebuilding after Cyclone Nargis in Myanmar in 2008 (*54*). Timely intervention relies on knowing when and where dengue will increase. Recent advances in technology, such as AI weather models, produce highly accurate forecasts of a cyclone’s track, intensity, and wind structure up to 15 days in advance (*55*). Combining these forecasts with our exposure-response estimates could form the basis of a cyclone–dengue early warning system that could trigger public health advisories, target vector control, and direct public health responses to the hardest hit areas with enough lead time to take action before, during, or immediately following a storm.

TC exposure may not be preventable, but post-storm preparedness for dengue prevention and public health resource targeting can be. We offer a framework for understanding where impacts may be greatest within a storm which can support public health preparedness and dengue response today and into the future.

## Data Availability

All data produced are available online at Zenodo. All code to reproduce the findings of this paper will be available online at github.

## Acknowledgments

We acknowledge the use of Anthropic’s Claude Code (Opus 4.5, 4.6, 5, and 5.5 as well as Sonnet 4.6 and 5) and Microsoft/GitHub’s Copilot for code assistance and refinement as well as language editing in the manuscript. We thank the Guatemalan Ministry of Health for sharing dengue case data for use in this research. We are grateful to all the Ministries of Health and other governmental health institutions that collect and share dengue case data with the public and from which this research benefitted. We thank the members of the Mordecai Lab, ECHO Lab, and Global Policy Lab at Stanford University for their insightful feedback on research methods, figure design, and the manuscript. We thank the Climate Change and Infectious Disease Initiative at Princeton University for their feedback and suggestions.

## Funding

EKS was supported by the NSF (DGE-2146755) and Stanford Data Science Fellowship. EAM was supported by the National Institutes of Health (R35GM133439) and the Stanford Doerr School of Sustainability.

## Author contributions

Conceptualization: EKS, ALS, RJ, MB, EAM

Data: EKS, ALS, MLC, KL, RJ

Methods: EKS, ALS, MLC, RJ, MB, EAM

Writing – original draft: EKS

Writing – review & editing: All authors.

## Competing interests

The authors declare no competing interests.

## Data, code, and materials availability

All data and code for replication can be found at Github and Zenodo. Dashboard to explore historical storm exposures across our sample is on Github. Links to be provided upon publication.

### Supplementary Materials

Materials and Methods

Supplementary Text

Figs. S1 to S28

Tables S1 to S4

## Notes

### Competing Interest Statement

The authors have declared no competing interest.

