## Supplementary Information for "Nonlinear effects of tropical cyclones on global dengue burden"

Corresponding author: emmars@stanford.edu


**The PDF file includes:**

Materials and Methods
Figs. S1 to S28
Tables S1 to S4

### Materials and Methods

#### *Dengue case data*

We combined dengue case data from multiple sources, including: the global dengue case dataset from (*1*); dengue case data from OpenDengue V1.3 (*56*) for country-months not included in (*1*); additional dengue case data provided directly from the Ministry of Health from Guatemala; and publicly available dengue case data by other Ministries of Health (Vietnam, India, Indonesia, Philippines) or from published research *(57–59)*. Raw dengue case data ranged in temporal resolution from weekly to monthly; annual-only records were excluded. When necessary, we aggregated all case data temporally to monthly and spatially to the administrative unit 1- or 2-level (depending on data availability), except for small island nations, for which we used the entire country as a unit (seven countries and territories: Barbados, Fiji, Grenada, Jamaica, New Caledonia, French Polynesia, and Singapore). Names of locations (ADM0, ADM1, ADM2, or other administrative boundaries) were harmonized across dengue case datasets to match global shapefiles from GADM (*60*) and NaturalEarth (*61*). To obtain incidence, used for visualization, we divided the case counts by administrative unit-year population counts from GHSL: Global population surfaces (see **Population** section). As described below, models used case counts with a population offset, effectively modeling incidence.

We excluded entire countries or territories based on the following criteria: (1) if it was not dengue endemic and did not have autochthonous transmission; (2) if there was insufficient temporal coverage (less than 2 years of data); (3) if it never experienced cyclone exposure (i.e., a tropical cyclone either did not occur during the time period with reported dengue data or during the TC wind sample from 1981-2022). In cases where entire countries were not considered dengue-endemic nationwide, but specific regions exhibited local transmission, we retained the relevant subnational regions (applicable for mainland China, **Fig. 1A**). For countries and territories meeting the initial inclusion criteria, we conducted additional screening of subnational units. In geographically expansive countries, vast inland regions that never experience tropical cyclones often have distinct ecological, climatic, and socioeconomic profiles, making them unrepresentative controls for cyclone-exposed units. To identify countries or territories where unexposed inland regions required unit filtering, we established a criterion requiring that at least 20% of a country’s or territory’s land area must have been historically exposed to tropical-storm-force winds (≥ 17.5 m/s). We used the following rule to determine unit retention: (1) countries or territories above the exposed-area threshold (or with no subnational division) retained all units; (2) archipelago nations were retained in full regardless of exposed area; and (3) non-archipelago countries or territories that had less than 20% of their area ever exposed to a tropical cyclone underwent specific unit selection based on the spatial scale of the dengue data (applicable to only Venezuela, Colombia, and Brazil). For countries or territories with ADM1-level data (Venezuela), we kept only the exposed units, while countries or territories with ADM2-level data (Colombia, Brazil), we kept all ADM2 units inside an exposed ADM1 (**Fig. S17**). In addition, we dropped any uninhabited administrative units (e.g., entire administrative units are a lake).

Our final dengue dataset consisted of 12,274,814 dengue cases across 1,906 administrative units in 30 countries and territories at the ADM0, ADM1, or ADM2 level between 1981-2022 (**Table S1**). Note that these numbers differ from the final estimation sample because unit-months may be excluded if data were missing for the outcome, exposure, or covariate. The full dengue dataset before estimation has been made publicly available (see **Data, code, and materials availability**).

#### *Tropical cyclone data*

We obtained cyclone wind fields using the modeling framework developed by (*62*), which produced global tropical cyclone maximum wind speed at a 30-arcsec resolution (~10km) for 1970-2022. While the original study aggregated exposures annually, here we applied the same wind field modeling approach to produce daily gridded maximum wind speeds for 1981-2022 overlapping with our dengue dataset. To match the spatiotemporal resolution of dengue records, we spatially aggregated daily maximum wind speeds across administrative boundaries (ADM0, ADM1 or ADM2) and aggregated daily cyclone wind speed to a monthly measure by finding the maximum wind speed within a given month to construct a monthly exposure measure.

For robustness checks as well as plotting purposes, we created a binary variable (exposed or unexposed to wind speeds ≥ 17.5m/s) as well as a categorical variable to represent the intensity of maximum cyclone winds using the following thresholds from the Saffir-Simpson scale, which classifies tropical cyclones based on wind speeds: no exposure (maximum wind speed <17.5 m/s), Tropical Storm [17.5, 33 m/s), Category 1 [33, 43 m/s), Category 2 [43, 50 m/s), Category 3 [50, 58 m/s), Category 4 [58, 70 m/s), and Category 5 (70+ m/s) (*38*).

#### *Precipitation data*

We extracted daily precipitation data for each unit from The Climate Hazards Center Infrared Precipitation with Stations (CHIRPS v3), which is a 40+ year, high-resolution quasi-global rainfall dataset, providing data from 1981 to near-present at a 0.05° × 0.05° resolution (*63*, *64*). For each spatial unit and day, we calculated area-weighted mean precipitation (mm) across all grid cells overlapping the unit, weighting each cell by the fraction of its area within the unit boundary. We aggregated to the monthly level by summing the daily unit means within each month and unit to obtain monthly cumulative precipitation (mm).

### ***Covariate Data***

#### *Temperature*

We extracted mean 2 m daily air temperature measurements for each unit in our sample from ERA5 reanalysis, which provides daily temperature values at a $0.25° \times 0.25°$ spatial resolution (*65*). For each unit and day, we calculated the mean temperature (°C) across all grid cells overlapping the unit, weighting each cell by the fraction of its area within the unit boundary. To allow for nonlinear temperature effects, we computed the second and third powers of temperature in each grid cell before temporal and spatial averaging, and then averaged daily values within each month within each spatial unit. We only include temperature in our robustness specifications.

#### *Population*

We extracted population values from the Global Human Settlement Layer (GHSL), 1975–2020 (*66*), which provides global population counts in 100 m pixels every five years from 1975 to 2020. For each unit and year, we summed population across all grid cells overlapping the unit, weighting each cell by the fraction of its area within the unit boundary. We created annual population counts by interpolating log population linearly between the five-year periods, so that growth compounds between estimates. We extrapolated to 2021 and 2022 by carrying forward each unit's annual population growth rate from 2015 to 2020 and visually checked that the resulting population series were reasonable.

#### *GDP per capita*

National GDP per capita (constant 2015 US$) came from the World Bank's World Development Indicators (*67*). However, the World Bank did not have data for Taiwan or New Caledonia. For Taiwan, we used the IMF's World Economic Outlook, anchoring Taiwan's GDP per capita at its 2015 US$ level and extending it using IMF real per-capita growth (*68*). For New Caledonia, we scaled France's constant 2015 US$ value by the territory's current price GDP per capita ratio to France, using World Bank data for New Caledonia (*67*).

#### *Niño 3.4 SST Index*

Niño 3.4 is the area averaged anomalies over the Niño 3.4 region (5°N–5°S, 170°–120°W) relative to a climatology of 1981-2010. It is computed from HadISST1 (*69*) and provided monthly from 1870 to present by the National Oceanic and Atmospheric Administration (NOAA) Physical Sciences Laboratory. We include the index as a single global series for robustness checks.

### ***Defining TC exposure***

We defined TC exposure using both wind speed and rainfall. For wind exposures, (*70*) provided modeled TC wind fields, and we constructed both continuous and categorical metrics of wind exposure for our main model or for robustness checks. In our main model, exposure was defined as the continuous maximum wind speed experienced in a given unit and month. We classified a unit-day as exposed if the unit had a maximum wind speed of ≥17.5 m/s (at or above tropical storm force wind), and maximum monthly wind speeds below 17.5 m/s were considered unexposed. These non-TC wind speeds were unobserved in our data and were therefore assigned a value of zero.

For rainfall exposures, however, no comparable TC-specific product exists, so we constructed a measure of TC-attributable rainfall. We obtained the main best-track positions from the International Best Track Archive for Climate Stewardship (IBTrACS v04r01), which is the most complete global collection of tropical cyclones available (*71*, *72*). We used these positions in two ways: (1) to match wind-exposed unit-days to specific cyclones (which is an essential step for isolating event durations to calculate rainfall anomalies and conducting storm-level counterfactual case attribution), and (2) to identify units that could plausibly have received rainfall from a cyclone passing overhead or nearby.

In order to be considered for a match, we required that IBTrACS recorded wind speed for a given storm reaching a peak wind speed above 17.5 m/s anywhere along its track. We did not require that the track made landfall, since storms can affect units without the storm center ever crossing land. Among eligible storms, we identified the nearest tropical cyclone as the IBTrACS storm whose track position (3- or 6-hourly fixes) came closest to a given unit boundary on that day and was within 500 km. When more than one storm passes within 500 km of a unit on the same day (0.9% of exposed unit-days), we attributed the day to the closer storm. Because storms can affect a unit over several days, a storm’s approach or departure days may have TC-force winds but have a track that is further than 500 km from a given unit. To avoid counting these as separate storm events, we assigned an unmatched wind-exposed unit-day to a storm if it was contiguous in time with days on which that storm's track was within 500 km of the same unit. We allowed a gap of one day to accommodate any potential error in track positions. We treated any remaining wind-exposed unit-days that could not be matched to an IBTrACS storm under these criteria as true exposures and gave them synthetic storm identifiers. We restricted all storm events to those overlapping with unit-months with reported dengue cases.

Our approach matched 99.4% (9,706 of 9,763) of unit-days with wind $\geq$17.5 m/s to an IBTrACS storm: 99.0% (9,688) directly and 0.4% (18) through contiguous days. The remaining 0.6% (57) receive synthetic identifiers. We assume these are real exposures even though they do not match a storm track in IBTrACS as IBTrACS aggregates data from multiple agencies who may not have recorded specific storms (*71*, *72*). We identified 628 storms that reached units through the wind criterion (617 IBTrACS storms and 11 with synthetic identifiers), all 617 IBTrACS storms of which also met the rainfall exposure criterion (detailed below), while 576 storms reached units only through the rainfall criterion. In total, we identified 1,204 storm events that overlapped with dengue surveillance data (1,193 IBTrACS storms and 11 with synthetic identifiers).

#### ***TC-attributable rainfall***

Once we matched storms, we identified cyclone-affected units that were wind-exposed, and then constructed a measure of TC-attributable rainfall. TC-affected unit-days can experience rainfall from a cyclone without ever experiencing cyclone-strength winds. Therefore, a unit-day was classified as plausibly TC rain-exposed if either the unit itself experienced a maximum wind $\geq$ 17.5 m/s or if a storm track passed within 500 km of the unit boundary that day (*73*). Storm tracks within the 500 km radius were also required to have wind speeds of at least 17.5 m/s, which excluded storm systems that had weakened to depressions by the time they neared land.

**Figure S18** shows an example of exposure classification for one storm in our sample, demonstrating the units exposed to wind, rain, or both. We tested the sensitivity of the rainfall exposure definition to the 500 km radius by also using 300 and 750 km as alternatives, and then we explored how this changed which units were classified as exposed and whether case attribution significantly changed as a result. We find our results are robust to alternate radii choices (**Fig. S19**).

We constructed a measure of TC-attributable rainfall using an anomaly approach with daily CHIRPS precipitation data. First, we grouped days by unit and storm to calculate the duration of specific storms affecting specific units. We summed observed rainfall over the number of exposed days (storm lengths ranged from 1 to 17 days in our sample, median length was 4, **Fig. S20**). Next, we estimated the unit's climatological rainfall for an event of that length to obtain a measure of how much rain normally falls absent a TC during this time of year. We define this as the median rainfall total across all “blocks” of consecutive non-TC days in the same unit that begin within ±15 days of the event's start day-of-year and fall within ±10 years of the event (or the available period at the 1981–2022 boundaries). To calculate a reasonable climatological median, we required at least three reference blocks, which all events in our sample met. We calculated a rainfall anomaly as the observed rain over the storm event minus the climatological median. If a storm event crossed a month boundary, the climatology was split between months in proportion to the days in each. In some cases, more than one storm affected the same unit in the same month, therefore, a unit's monthly TC rainfall anomaly was the sum over all storms that affected it that month.

We used the TC rainfall anomaly to calculate background rainfall: the rain that would have fallen absent the TC. In months with a TC exposure, this was calculated as total monthly rainfall minus the monthly TC rainfall anomaly. In months without TC exposure, background rainfall equaled total rainfall. A storm could bring less rain than climatology over its exposure days (19% of storm-unit-months in our sample); in those cases, the anomaly was negative and background rainfall exceeded total observed rainfall. See **Figure S5** for a visualization of the approach to construct the TC rainfall anomaly.

#### ***Sample characterization***

Our data contain 12,274,814 dengue cases reported between May 1981 to December 2022 across the Americas, Asia, and Oceania (**Fig. S1, Table S1**). Of the 125 countries and territories that experienced tropical storm strength winds (≥17.5 m/s) between 1981 and 2022 (**Fig. S2**), 89 are considered dengue-endemic (*74*), and our sample covers 30 (34%) of them (**Fig. 1A**), representing 72% (2.1 billion) of the people living in TC-exposed, dengue-endemic areas (**Fig. S21**). To our knowledge, this study includes the largest sample over space and time used to characterize the relationship between cyclones and dengue to date. Dengue transmission levels varied across the included countries, territories, and their subnational units (**Fig. 1B and C**), from sporadic transmission following importations in suitable environments such as in parts of mainland China (~1 case per 100k population per year) and Taiwan (14/100k) to hyperendemic settings with year-round transmission, such as in Costa Rica (>300/100k) or Thailand (>90/100k) (**Fig. S3, Fig. S22**). The sample included a total of 1,204 unique cyclone events across 1,906 administrative units, with cyclone frequency varying substantially across countries and territories: some experienced only one cyclone over the sample period, while others experienced multiple exposures every year for decades (**Fig. 1D**, **Fig. S22**). Within countries and territories, cyclone exposure varied in timing, intensity, and location (**Fig. S23**).

#### ***Estimating the dengue-cyclone responses***

We merged data on tropical cyclone wind speed, precipitation, population, and dengue cases at the administrative unit-month level to construct a panel. Our final estimation sample consisted of 254,655 unit-month observations: 1,906 units across 30 countries and territories from 1981 to 2022. To obtain an estimate of how dengue responds following a cyclone, we used a distributed lag nonlinear model (DLNM) in a fixed effects panel regression that took the form:

$$\log \mathbb{E}[Y_{it}] = s_W(W_{it}; \eta_W) + s_R(R_{it}; \eta_R) + \alpha_{i,moy} + \gamma_{c,y} + \log(\text{pop}_{it})$$ (**Eqn. 1**)

Where:

$$s_W(W_{it}; \eta_W) = \sum_{\ell=0}^{L} \sum_{j=1}^{3} \sum_{k=1}^{3} b_j(W_{i,t-\ell}) \, c_k(\ell) \, \eta_{W,jk}$$

$$s_R(R_{it}; \eta_R) = \sum_{\ell=0}^{L} \sum_{j=1}^{3} \sum_{k=1}^{3} r_j(R_{i,t-\ell}) \, c_k(\ell) \, \eta_{R,jk}$$

$\mathbb{E}[Y_{it}]$ is the expected number of reported dengue cases in unit $i$ and month $t$ estimated via Poisson pseudo-maximum likelihood. $W_{i,t-\ell}$ is the maximum sustained tropical cyclone wind speed (m/s) in unit $i$ and $\ell$ months before $t$; $R_{i,t-\ell}$ is the total monthly rainfall (mm) in unit $i$ and $\ell$ months before $t$; $s_W$ and $s_R$ are crossbasis functions describing the joint exposure–lag–response for wind and rainfall, respectively, with $\eta_{W,jk}$ and $\eta_{R,jk}$ as their coefficients estimated in the regression (see below for full description of the crossbasis specification (*75*). $\alpha_{i,moy}$ are unit-by-calendar month fixed effects to account for stable baseline differences across units (e.g., elevation) as well as each unit's seasonal cycle (e.g., typical dengue and rainfall seasonality). $\gamma_{c,y}$ are country-by-year fixed effects to account for country-wide annual shocks and long term trends over time (e.g., changes in surveillance or economic development). $\log(\text{pop}_{it})$ is included as an offset so that the model estimates effects on dengue incidence rather than case counts, which accounts for population growth within units over time. The model therefore compares dengue incidence in the same administrative unit and calendar month across years with different intensity of wind and rainfall exposure, while also accounting for common shocks to all units within the same country or territory and year. This model isolates the extent to which dengue in a given location departed from its typical month-specific value, accounting for broader jurisdiction-level shocks in that year, and whether this departure tracks with anomalies in wind and rain exposure.

The TC wind and total rain responses are identified from different sources of variation. Because our measure of wind is only non-zero during a cyclone, the wind response is identified from variation in cyclone timing, intensity, and location. We compare a unit's incidence after a cyclone with its incidence in the same calendar month in other years, relative to other units and months in the same country or territory that year. The rainfall response is instead identified from both cyclone and non-cyclone months: we compare a unit's incidence in months that were wetter or drier than usual with its incidence in the same calendar month in other years, relative to other units and months in the same jurisdiction that year. We used Conley space-time standard errors, a common approach in the climate econometrics literature that allows for correlation across units within 500 km and within a unit up to 12 months apart (*76*, *77*). We test the sensitivity of inference to alternative standard error estimators and find inference to be robust to different clustering methods (**Fig S24**).

#### ***DLNM crossbasis specification***

Each crossbasis in **Equation 1** is built from the products of a natural cubic spline in exposure ($b_j$ for wind, $r_j$ for rainfall) and a natural cubic spline in lag ($c_k$), over a maximum lag of $L = 4$ months, as detailed below. For a natural cubic spline, the degrees of freedom (df) are set by the number of internal knots. In our model, each exposure spline has two internal knots (3 df), and the lag spline has one internal knot at lag 2 plus an intercept (3 df). Therefore, each crossbasis in our model has 9 coefficients ($\eta_{W,jk}$ and $\eta_{R,jk}$) and all 18 are estimated jointly, so the wind response is estimated holding rainfall fixed, and vice versa.

##### *Exposure knots*

For wind, exposure knot placement was chosen based on hypotheses around the level of infrastructure damage from exposure to specific wind speeds and how that may translate to increased mosquito breeding habitat or human-mosquito contact. Wind knots were placed at 33 and 50 m/s (Category 1 and Category 3 thresholds, respectively) with boundary knots at the minimum and maximum observed wind speeds (0 and 74 m/s) (**Table S2**). For rain, exposure knot placement was intended to maximize flexibility at low and high levels of rain to allow the response to bend near the ends of the observed range, consistent with the hypothesized nonlinear relationship between rainfall, vector abundance, and transmission (*30*). Rainfall knots were placed at the 10th and 90th percentiles (13 and 363 mm, respectively) with boundary knots placed at 0 mm and 898 mm (99.9th percentile).

##### *Lag knots*

For both wind and rainfall, the lag spline has one internal knot at lag 2 (the midpoint of the lag window) to allow the shape of the response to differ between early and later lags without overfitting on each individual lag. We chose a maximum of $L = 4$ months for three reasons: (1) studies of rainfall and dengue generally find effects emerging within one to four months, consistent with the time needed for mosquito development, viral incubation, transmission, and case reporting (*6*, *7*, *34*, *40*); (2) longer lags increasingly extend into the following dengue season (only 5% of storm-exposure months fall in the next season at lag 4, which rises to 31% at 8 months, and 67% at 12), and here we focus on how much a cyclone affects dengue in the same season (though extending effects into future seasons is an area for future research); and lastly, (3) using the same lag window for wind and rain makes their responses comparable and allows cases to be summed across each channel to calculate the cumulative effect over one period.

Although we selected four months of lags as the main specification using *a priori* mechanistic understanding derived from the scientific literature, we also investigated this choice empirically by estimating lag-specific effects from a model where we extended lags to 12 months (**Fig. S7**).

We found that exposure to cyclone winds had delayed impacts on dengue incidence. Incidence peaked two months after exposure and then returned to baseline by month four post-exposure for all categories except Category 4+, where incidence remained elevated at the end of the lag window. Inclusion of longer lags (up to 12 months post-exposure) and allowing each lag to be estimated freely shifted the timing of the peak effect one month later (month 3 instead of 2) for Category 2-4 exposures, but did not change the shape of the response or the timing of when effects returned to baseline (**Fig. S7A**). The rain effect peaked at month 2 and then declined thereafter, crossing zero by month 4 and remaining negative or null until month 12. The shape we observe after lag four may begin to estimate impacts to dengue in the off season or following season when many other factors may be driving dynamics. Thus, we find that the choice of lag length alters the magnitude of the response curves more than the shape of either response. Across lag windows, the exposure levels for which dengue rises or falls and the direction of each response are generally stable (**Fig. S7**). On the other hand, the magnitude of effects accumulates over the window, where longer windows continue to add effects that shorter windows do not capture, so attribution estimates may scale with lag length. Our main results (**Figs. 2-4**) focus on a lag window of 0-4 months following exposure.

#### *Cumulative effect*

To summarize the dengue response to cyclone exposure over the month of exposure and the following 4 months, we converted the crossbasis coefficients (which are not individually interpretable because each is a weight on the product of two spline functions) to lag-specific incidence rate ratios (IRRs). **Equation 2** shows the IRR at exposure $x$ and lag $\ell$ is:

$$\mathrm{IRR}(x, \ell) = \exp\left(f(x, \ell) - f(x_0, \ell)\right)$$ **(Eqn. 2)**

where $f(x, \ell)$ is the fitted crossbasis contribution of exposure $x$ at lag $\ell$, and $x_0$ is the reference value (0 m/s for wind, 0 mm for rainfall). Because the two crossbases enter the model additively, each IRR holds the other exposure at its reference. We evaluated wind from 17.5 m/s (the tropical storm threshold) to 75 m/s, and rainfall from 0 mm to the 99.9th percentile. Each lag-specific IRR describes the change in incidence in a single month $\ell$ months after exposure. Because our model is multiplicative (log link) and the crossbasis is not interacted with season, at a given lag, a storm of a given intensity has the same proportional effect in every season, and the unit-by-calendar-month fixed effects make the effect relative to a unit’s own seasonal baseline (e.g., a storm that reaches 50 m/s wind speeds increases incidence by the same percentage in March as in September, even if baseline incidence was much lower in March). Summarizing the lag-specific IRRs as a single percent change over the lag window therefore requires a choice of how to combine lags.

Here, we average the lag-specific IRRs with equal weights (**Equation 3**), which corresponds to calculating the percent change in cases under constant baseline dengue incidence (the same expected dengue incidence in each month of the window), which provides a dose-response that is independent of when in the dengue season our storms happened to occur. Alternatively, each lag can be weighted by its share of baseline cases after observed storms in our sample, which gives the percent change in total cases given when those cases actually fall in the season, but ties the estimate to the storms in our sample and their timing relative to the dengue season. For instance, a storm that hits before the dengue peaks places its lagged effects on high-incidence months, while one that hits as the dengue season declines places them on low-incidence months.

Therefore, equal weighting across lags yields a more generalizable dose-response. Our main response curves use these equal weights (**Fig. 2A-B**), but we also test the weighted baseline and find that both approaches yield nearly identical curves (**Fig. S25**). This could be because TC exposure is spread roughly evenly around when dengue peaks in each unit (46% of exposed months have TCs that occur before dengue season peaks, 12% occur in the peak month, and 42% after). When pooled across exposures, storms that hit with rising incidence pre-peak versus those that hit with falling incidence post-peak roughly offset so that baseline incidence varies little when averaging across lags in the pooled model, where each lag holds 16–22% of post-exposure baseline cases compared with 20% under equal weights. However, for case attribution, seasonal timing of cases is directly relevant to the calculation, so we apply each lag-specific effect to the unit's predicted cases in that month, which weights each lag by its baseline incidence in each month.

We summarize the total response to an exposure over the lag window as the percent change in cumulative dengue incidence over the exposure month and the following $L$ months ($L = 4$), relative to no exposure (**Fig. 2A–B**) using equal weighting (simple averaging of the lag-specific IRRs):

$$\%\Delta x = 100 \left( \frac{1}{L+1} \sum_{\ell=0}^{L} \mathrm{IRR}(x, \ell) - 1 \right)$$ (**Eqn. 3**)

#### *Evaluating the joint effect at example background conditions and observed exposure combinations*

The model is fit on total monthly rainfall, so a storm month’s total rainfall consists of both rain that a TC delivers as well as background rain (rain that fell regardless of the storm). Given the nonlinear relationship between rainfall and dengue, the impact of TC-attributable rain depends on how wet the month would have been without the storm. For **Fig. 2C**, we fixed background rainfall $b$ at its median in TC-exposed months (200 mm) to highlight how dengue incidence responds to any combination of exposures a storm could bring in a typical TC month in our sample. We predicted over a range of wind values (17.5–75 m/s) and rain values (0–898 mm [99.9th percentile of observed rainfall values]). Each prediction is compared with the same month without the storm (no TC wind, at 200 mm of background rain). At each lag $\ell = 0 - 4$, the joint IRR combines the change in log incidence from wind (0 to $x_w$) and from rainfall ($b$ to $b + x_r$, **Equation 4**):

$$\mathrm{IRR}(x_w, x_r, \ell) = \exp\left[g(x_w, \ell) - g(0, \ell) + f(b + x_r, \ell) - f(b, \ell)\right]$$ (**Eqn. 4**)

where $g$ and $f$ are the fitted wind and rainfall crossbasis functions each evaluated relative to its reference. We averaged over lags, converted to a percent change in dengue incidence using **Equation 3**, and plotted the response surface, which represents each hypothetical exposure combination. The surface should not be interpreted as the sum of **Fig. 2A** and **2B** because the effects are combined at each lag before averaging across them. Contour lines on the response surface mark the combinations of exposures that increase, decrease, or do not change dengue incidence. We repeated this process (1) at other background rain conditions to understand how combined wind- and rain-driven TC-dengue impacts differ in drier or wetter months (**Fig. S9**), and (2) for each observed exposure at its own wind speed, TC-attributable rainfall, and background rainfall to show how actual storms map onto the wind-rain surface in **Fig. 2C and Fig. S10**, and their corresponding impact on dengue.

#### *Estimating TC-attributable dengue cases*

We used the fitted model to estimate the number of dengue cases attributable to each tropical cyclone following (*78*). For each unit $i$ exposed to storm $s$, we compared the predicted number of dengue cases under observed storm exposure with the predicted number of cases had that storm not occurred (the counterfactual). Both predictions come from the same fitted model. The counterfactual removes only storm $s$'s wind and TC-attributable rain, and holds the fixed effects, population offset, and all other exposure history at their observed values. We computed the cases attributable to storm $s$ in unit $i$ by summing the difference over lags 0–4 (**Eqn. 5**):

$$AN_{s,i} = \sum_{l=0}^{4} AN_{s,i,l} = \sum_{l=0}^{4} (\hat{Y}_{i,t_0+l} - \hat{Y}_{i,t_0+l}^{(-s)})$$

(**Eqn. 5**)

where $t_0$ is the month the storm reached the unit, $\hat{Y}_{it}$ is predicted cases under observed exposure, and $\hat{Y}_{it}^{(-s)}$ is the same prediction with storm $s$ removed. Positive attributable numbers (ANs) indicate cases added by the storm, while negative ANs indicate a reduction in cases. Because the counterfactual removes only the focal storm, other storms reaching the same unit-month stay in place. This occurs in 24% of unit-months with any TC exposure and 2.1% of unit-months for TC wind exposure specifically. Thus if two storms affected a single unit-month, we set wind in month $t_0$ to the maximum delivered by any other storm that reached the unit that month (or zero if none did) and subtracted storm $s$'s TC rainfall anomaly from total rainfall. Therefore, for storms that co-occur in the same month, the weaker storm is attributed no wind effect, while the stronger storm is attributed only the effect of the wind it added above the weaker one. For example, a Category 5 storm that shares a month with a Category 3 storm is credited with the difference in risk between Category 3 and Category 5 winds, not the full effect of Category 5 winds. Summed across storms, these estimates likely understate the month's total wind effect by the effect of the weaker storm's wind, but because this occurs in a small subset of our sample, the effect on attribution is likely small. We use the monthly maximum wind speed because the dengue case data are reported monthly, and we do not have the temporal resolution required to separate the effects of two storms in the same month.

Unit and country or territory totals (**Fig. 4**) are the sum of these storm-specific estimates across all storms that reached each unit. However, storm-specific estimates do not sum to the total effect of all storms in a unit-month because the model is nonlinear (the estimates are not additive when storms co-occur), so the unit and country or territory totals may differ from the effect of removing all storms at once.

We estimated the contribution of rain or wind by removing only the wind or rainfall associated with a given storm, while keeping the other at its observed value. This allowed us to separate the two channels and define the dominant channel as the exposure with the larger absolute contribution. Because storms late in a country or territory's record have truncated lag windows, we report sample-wide results as the mean attributable cases per storm rather than a total. **Fig. 3C** shows the net attributable cases and the contributions of wind and rainfall for three example storms.

We report TC-attributable cases in two ways, which differ in their denominator. Long-run burden shares (**Fig. 4**) divide by reported cases, so that they describe the fraction of the observed dengue burden attributable to TCs. Storm-level measures (**Fig. 3**) divide by model-predicted cases, because they describe a single storm's effect over a five-month window in which reported cases can be zero or missing. We calculated each unit's TC-attributable share using Equation 6:

We also expressed attributable cases as a share of reported cases, calculated using **Equation 6**:

$$share = 100 \times \frac{\sum AN}{\sum Y}$$ **(Eqn. 6)**

where attributable and reported cases are summed over the same units and months. For each unit, we summed attributable cases over all storms that reached the unit and divided by the unit's reported cases over the sample period to get the share of dengue cases attributable to TCs (**Fig. 4A**). For each country and territory, we calculated the total share of TC-attributable cases by summing attributable cases over all of its storm-affected units and dividing by observed reported cases in all of its units in the fitted sample, including those no storm reached. To decompose each jurisdiction's share by storm wind intensity, we assigned each storm to a group according to the strongest wind experienced by any of its units, summed attributable cases over the storms in each group, and divided by the same jurisdiction-wide reported cases, so that the group shares sum to the net share **(Fig. 4B**). Groups were defined as rain-only, tropical storm, Category 1, Category 2, Category 3+.

To compute TC-attributable shares for each affected unit for individual storms, we divided each unit's attributable cases at lag $l$ by its predicted cases in that month, $AN_{s,i,l}/\hat{Y}_{i,t_0+l}$, and computed the storm-wide share by dividing attributable cases summed over all storm-affected units by their predicted cases summed over the same units (**Fig. 3B**). **Figs. 3A** and **3D** show each storm's effect as a percentage change in cases over months 0–4, where the change is calculated from the storm's actual wind and rainfall, relative to the counterfactual without the storm. **Fig. 3A** shows this for each affected unit for three example storms, and **Fig. 3D** for every storm in the sample.

We obtained 95% confidence intervals by Monte Carlo simulation (*78*), drawing 1,000 sets of wind and rainfall coefficients from a normal distribution using the space-time Conley covariance matrix and re-calculating attributable cases across units, storms, and countries and territories for each draw. Intervals are the 2.5th and 97.5th percentiles of the draws.

Model performance was also assessed by comparing the predictions to observed cases across all months of our study period, and we find high correlation between the two, suggesting that our model captured dengue dynamics sufficiently and that our predictions of the counterfactual state absent a storm were reasonable (**Fig. S26**).

### Heterogeneity analysis

We tested whether the impacts of TC rain and wind exposure on dengue incidence depend on existing conditions of a location by interacting our main response curves with the following hypothesized moderators: average baseline dengue incidence, average long-run rainfall, average GDP per capita, and average frequency of TC exposure. We constructed each moderator in the following way:

- Baseline dengue incidence was calculated as the log of each unit's mean monthly dengue incidence per 100,000 people over its sample. We exclude months with TC exposure (excluding months with TC wind and/or TC rainfall), so the moderator was not derived from the observations used to estimate the exposure response. Units with fewer than 24 months or with no reported cases in them were excluded.
- Long-run rainfall was calculated as the unit's mean total monthly rainfall (CHIRPS) over the study period.
- GDP per capita was calculated as the log of mean annual GDP per capita over the study period. The data we used were only reported at the national level, so all units in a country shared the same value.
- TC exposure frequency was calculated as the unit's mean number of TC-exposed months per year over its study period, where a month counted as exposed if maximum wind speed reached $\geq 17.5$ m/s or a storm passed within the rainfall radius. Units that were never exposed take a value of zero.

Using **Equation 7**, we fit a single joint model in which each crossbasis (CB) is interacted with the moderators that took the form:

$$
\begin{aligned}
\log \mathbb{E}[Y_{it}] = \; & \mathbf{CB}^{R}_{it}\,\boldsymbol{\phi} + \mathbf{CB}^{W}_{it}\,\boldsymbol{\theta} \\
& + Z_i^{\text{rain}} \left( \mathbf{CB}^{R}_{it}\,\boldsymbol{\phi}^{\text{rain}} + \mathbf{CB}^{W}_{it}\,\boldsymbol{\theta}^{\text{rain}} \right) \\
& + Z_i^{\text{GDP}} \left( \mathbf{CB}^{R}_{it}\,\boldsymbol{\phi}^{\text{GDP}} + \mathbf{CB}^{W}_{it}\,\boldsymbol{\theta}^{\text{GDP}} \right) \\
& + Z_i^{\text{end}} \left( \mathbf{CB}^{R}_{it}\,\boldsymbol{\phi}^{\text{end}} + \mathbf{CB}^{W}_{it}\,\boldsymbol{\theta}^{\text{end}} \right) \\
& + Z_i^{\text{TC}} \left( \mathbf{CB}^{R}_{it}\,\boldsymbol{\phi}^{\text{TC}} + \mathbf{CB}^{W}_{it}\,\boldsymbol{\theta}^{\text{TC}} \right) \\
& + \alpha_{i,\text{moy}} + \gamma_{c,y} + \log(\text{pop}_{it})
\end{aligned}
$$

(**Eqn. 7**)

The crossbases, fixed effects, offset, and lag window are the same as in the main model (**Eqn. 1**). Each moderator $Z_i^m$ is constant within a unit and centered at its median across fit-sample unit-months. Because the moderators are centered, $\phi$ and $\theta$ give the rainfall and wind responses, respectively, for a unit at the median of all four moderators. $\phi^m$ and $\theta^m$ shift those responses per unit change in moderator $m$. We obtained moderator-specific curves by evaluating each moderator at its 10th and 90th percentiles, holding the others at their medians. **Figure S27** shows the distribution of values for each moderator. We fit the moderators jointly so that each moderator's effect on the wind and rain curves is estimated holding the others constant. The moderators are only weakly correlated. The largest pairwise correlation was between GDP and TC frequency ($r = -0.37$), and all others are $|r| \leq 0.12$. While including all parameters in the same model makes the standard errors noisier, they are all identifiable. When we fit each moderator interaction in separate models, the conclusions match the joint model, in that no moderator significantly changes the wind or rain response. The main limitation for having all the moderator interactions in the same model is not multicollinearity but rather limited independent variation for some moderators.

For each moderator and exposure channel, we tested whether the interaction coefficients were jointly zero (for example, $\theta^{GDP} = 0$) by computing p-values using permutation tests. For each moderator, we shuffled country means across countries and territories and unit-level deviations within them, holding the other three fixed. We then refit the joint model and compare the observed Wald statistic with its distribution over 99 permutations.

Using permutation tests that account for the moderators being constant within units or within countries and territories, we detected no significant heterogeneity in the rainfall or wind response by any moderator (all $p \geq 0.15$; **Fig. S11**). The absence of detectable heterogeneity should not be considered strong evidence that the response curves are uniform across settings, as tests are likely underpowered to detect differences for two reasons: (1) storms that produce high wind speeds are rare in our sample, leaving too little data support to compare the upper end of the wind response across moderator levels, and (2) our constructions of GDP per capita and TC frequency are at the national or territorial level, so their statistical tests rest on comparisons between the 30 countries and territories in our sample, rather than leveraging within-jurisdiction variation. Tests of the rainfall response by dengue endemicity and long-run rainfall, which exhibit substantial subnational variation, are still affected by limited data support at the extremes and show no significant heterogeneity.

### Distance from storm track analysis

To test whether wind- and rain-driven effects on dengue have different spatial extents or patterns, we decomposed storm attribution by each unit's distance from the storm track. For each unit-storm, we took the minimum distance between the IBTrACS track and the unit boundary across all days of the storm to assign to a distance band: track crosses the unit (0 km), >0–50 km, >50–100 km, >100–200 km, >200–300 km, and >300–500 km. We then classified each storm by the highest maximum sustained wind it delivered to any exposed unit: rain-only (<17.5 m/s, no unit received tropical-storm-force wind), tropical storm [17.5–33 m/s), Category 1–2 [33–50 m/s), or Category 3+ (≥50 m/s). For each combination of distance band and storm intensity, we summed net attributable cases over months 0–4 across unit-storm exposures and divided by the predicted cases with each storm removed, giving the net percent change in cases due to TCs. Confidence intervals reflect two sources of uncertainty: uncertainty in the model estimates and variation across storms. We repeated the calculation 1,000 times, each time drawing a new set of model coefficients and resampling the storms in each distance band and intensity group with replacement. We reported the 2.5th and 97.5th percentiles of the resulting percent changes. To separate wind-driven from rain-driven effects, we repeated the attribution for each distance band across all storms, removing only the storm's wind or rain.

The largest increases came within 100 km of the storm track, where winds were strongest, peaking 2 months after the storm. This pattern reflects the spatial footprint of wind and rain in our sample. Almost all (95%) of the Category 2+ wind exposures occurred within 100 km of the storm track, and the share of exposures reaching tropical storm strength wind speeds fell from 62% where the track crossed the unit to under 1% beyond 450 km. TC-attributable rainfall, by contrast, declined gradually with distance but extended across the full 500 km radius and varied widely within each distance band (**Fig. S6A–B**). This is consistent with previous research on tropical cyclone structure, in which the strongest winds are concentrated in the eyewall near the storm center (typically 20–100 km in diameter), while rainfall extends asymmetrically through spiral rainbands into an outer region typically 350–500+ km from the storm center (*79–82*). Dengue impacts aligned with the spatial footprints of these exposures. Wind-driven increases were concentrated almost entirely in the area around the storm track (92% within 100 km), while decreases extended further (64% within 100 km). In contrast, both rain-driven increases and decreases occurred across the full 500 km radius, but decreases outweighed increases in every distance band (**Fig. S6D**). Because wind-driven increases were largely absent beyond 100 km from the storm track, rain-driven declines dominated, such that exposures beyond 100 km resulted in overall decreases in dengue.

### Additional checks

#### *Checking differences in dengue response between TC rain versus non-TC rain*

Our modeling approach assumed that TC rain impacts dengue through the same pathways as rain from other sources (non-TC rain), such that a millimeter of TC rain has the same effect on dengue as a millimeter of non-TC rain, where both operate through standing water effects on breeding habitat and mosquito abundance. This assumption directly informed how we modeled rainfall exposure, in that dengue does not just respond to the rain that falls because of a storm, rather dengue responds to the total rainfall conditions, which is a combination of storm rain and background conditions present at the time a storm hits.

To test this assumption, we added our constructed measure of TC rain (the anomalous rain above the climatological median) to our main model as a new crossbasis. Because total rain already includes TC rain, holding total rain and wind fixed means the TC-rain crossbasis measures the difference between the effect of a millimeter of TC rain and a millimeter of non-TC rain. We test whether this difference is zero with a joint Wald test on the TC-rain coefficients. A difference between TC and non-TC rain could also arise from how storms deliver rain rather than how much, for example in a few days rather than spread across the month. We therefore repeated the same test in separate model fits that added controls for peak one- and three-day rainfall depth and their share of the monthly total as well as for rain rate (mm per wet day and days with ≥20 mm). Because TC months were wetter than non-TC months, a difference could also reflect a total rain curve that was not flexible for extreme rainfall values, so we repeated the same test but used a more flexible total rain crossbasis specification (adding interior knots at the 50th, 75th and 97.5th percentiles of total monthly rainfall versus two at the 10th and 90th percentiles in the main model specification). Finally, we repeated the test after dropping Taiwan and then the Philippines, which contributed most of the wettest TC months.

Across the majority of the TC rain distribution (10th–90th percentiles, −3 to 113 mm above background), TC rain did not affect dengue incidence differently than an equal amount of non-TC rain (all 95% CIs include zero). Differences only emerged in the most extreme cases (top ~4% of TC months), where TCs delivered an extra 200 mm or more of rain above background conditions (**Fig. S28**). At these rainfall levels, TC rain was associated with a smaller increase in dengue than an equal amount of non-TC rain, and this difference persisted after adding the controls for how rain was delivered, allowing a flexible total rain curve, and excluding Taiwan. When excluding the Philippines, this difference emerged even earlier (~70 mm of TC rainfall). However, these differences are estimated imprecisely as few TC months deliver this much rain.

#### *Alternative model specifications*

To assess whether the estimated wind and rain responses depended on modeling choices, we re-estimated the main model under a range of alternative specifications and compared the resulting curves with the main estimates (**Fig. S12**). The alternatives varied: knot placement in the exposure bases, fixed-effects structure, functional form of exposure (binned and polynomial terms in place of natural splines), covariates included (concurrent and lagged temperature, the Niño 3.4 ENSO index, and lagged dengue incidence), and population handling (with a log-population control replacing the offset). Across these alternative specifications, wind and rain responses were largely consistent with the greatest differences in responses for the following four specifications:

(1) Limiting the rainfall crossbasis to one knot flattened the rain response, likely because a single knot does not provide enough flexibility to capture both the rise and decline in dengue with increasing precipitation that has been previously hypothesized (*30*);

(2) Replacing country-by-year with unit-by-year fixed effects flattened the wind response at the highest wind speeds, likely because unit-by-year fixed effects remove comparisons between exposed and unexposed units within the same year, leaving only a unit's own months to identify the effect and this provides little variation for the few units hit by extreme storms;

(3) Replacing country-by-year fixed effects with country linear trends flattened the rain response, likely because national-level shocks that affect both rainfall and dengue (e.g., hot, dry El Niño years that coincide with large epidemics) are no longer removed by the fixed effects structure. The estimate would then represent a combination of the local relative effect of rain on dengue and the effect of a nationwide wet or dry year, so a flatter slope means that within country and year drivers of dengue are bigger factors than year-to-year nationwide swings.

(4) Adding temperature or ENSO as covariates slightly increased the magnitude of the rain response, likely because both capture warmer conditions that favor dengue transmission, but may coincide with less rain, so omitting either flattens the rain response.

#### *Reporting dropout*

We hypothesized that there could be reductions or complete missingness in dengue incidence post-cyclone exposure because storms could disrupt surveillance and healthcare access. We tested whether reporting stopped (no cases reported) after cyclone exposure using a linear probability model, where the outcome was 1 if missing, and 0 otherwise, which we regressed on exposure leads and lags. We fit two linear probability models using ordinary least squares (OLS) regression with fixed effects (**Equation 8**). One model used any TC exposure as a binary predictor, and the other used a categorical measure of exposure intensity. Both include exposure lags and leads and took the form:

$$
\begin{aligned}
M_{it} = {} & \beta_{L0}E_{i,t} + \beta_{L1}E_{i,t-1} + \beta_{L2}E_{i,t-2} + \beta_{L3}E_{i,t-3} + \beta_{L4}E_{i,t-4} \\
& + \beta_{F1}E_{i,t+1} + \beta_{F2}E_{i,t+2} + \beta_{F3}E_{i,t+3} + \alpha_{i,moy} + \delta_{c,y} + \varepsilon_{it}
\end{aligned}
$$

(**Eqn. 8**)

$M_{it} = 1$ if the dengue case count for unit $i$ in month $t$ is missing and 0 otherwise. $E_{i,t} = 1$ if unit $i$ was exposed to at least one TC in month $t$. $\beta_{L0}, \ldots, \beta_{L4}$ are the changes in the probability of a missing report 0–4 months after exposure, matching the main model lag window. $\beta_{F1}, \beta_{F2}, \beta_{F3}$ are leads, included as a placebo to check that future storms should not affect current reporting (1-3 months before exposure). The fixed effects match the main model specification: $\alpha_{i,moy}$ are unit × calendar-month fixed effects and $\delta_{c,y}$ are country × year fixed effects. The second model replaced $E_{i,t}$ with four categorical intensity indicators, where each exposed month was assigned to one tier based on the maximum sustained wind of its dominant storm: nearby exposure with no TC-force wind (<17.5 m/s), tropical-storm wind [17.5–33 m/s), Category 1–2 wind [33–50 m/s), or Category 3+ wind ($\geq 50$ m/s). All four tiers are estimated together in one regression with the same fixed effects, so the coefficients represent the changes in the probability of a missing report 0–4 months after an exposure to a specific intensity tier. Country × year fixed effects could absorb any reporting dropout that affected a whole country- or territory-year, so we also estimated both models with year fixed effects $\delta_y$ instead of $\delta_{c,y}$. Standard errors match those used in the main model. For each exposure definition, we tested for post-exposure reporting dropout (complete missingness) using a joint Wald test that checks if all lags and leads were zero (**Fig. S16**).

Under the main model fixed effects, TC exposure did not change the probability that a unit-month's report was missing in the months after exposure (joint $p = 0.66$) or before it ($p = 0.58$). This held across exposure to increasing storm intensity (joint $p \geq 0.13$ for lags). When country-by-year fixed effects were replaced with year fixed effects to account for the possibility that entire country-years could stop reporting post-cyclone, we found that exposed unit-months were about 2–3 percentage points more likely to be missing, but by a similar amount before and after exposure (**Fig. S16**). This suggests that years with more storms within a country or territory also had more missing data, and that this difference was not storm-induced, rather it could indicate that there were persistent differences in more frequently exposed locations than less frequently exposed locations that could be reflective of other factors such as surveillance capacity. More challenging to detect is whether there was underreporting due to the storm, which we were not able to directly test. However, if present, underreporting would bias our estimates toward zero, and our results would reflect an underestimate.

#### *Dengue susceptibility*

A major concern in estimating how extrinsic drivers affect infectious diseases is whether population immunity might mask or exacerbate those effects. Specifically, population susceptibility, or the share of people that lack immunity, could affect our estimates of the impact of cyclones on dengue in two ways: (1) if susceptibility is correlated with when and where storms strike then our estimates would be confounded, or (2) if susceptibility modifies the response, for instance if storms cause more cases where more people are susceptible, then our average response curve would hide that variation. We address these two concerns with the following approach:

(1) **Dengue susceptibility as a confounder.** Our main model includes unit-by-calendar-month and country-by-year fixed effects, which absorb anything specific to a unit's calendar month (e.g., seasonality) and any shock common to a country or territory in a given year. A confounder would therefore have to vary across years within a unit’s calendar month or across units within a country or territory-year, and also be correlated with storm exposure and dengue. We tested the following:

   (a) Storm timing may be correlated with transmission dynamics such as rising or falling cases that occur earlier or later than the usual dengue season for a given location and month. This type of departure from “normal conditions” within a month would not be absorbed by our unit-month fixed effects, which capture a unit's typical seasonal timing, nor by country-by-year fixed effects, which removes the average level for an entire country-year rather than accounting for month-to-month dynamics within that year. If storms tend to strike during abnormal dengue seasonality for a given unit, cases may reflect anomalous conditions even before a storm arrives, and so future storms might be predictive of current dengue due to these departures. We tested this by adding TC leads to the main model specification (**Fig. S14**).

   (b) Susceptibility varies within units year-over-year as outbreaks deplete the susceptible pool and immunity builds or if new serotypes are introduced. If storms co-occur with periods of high or low susceptibility, our response curves would show larger or smaller effects of cyclones on dengue, respectively. Because we do not observe susceptibility or serotype circulation directly, we follow (*1*) and include different measures of lagged dengue incidence as a proxy for susceptibility in our main model. Specifically, we construct the following measures:

   - *Prior season incidence*, to proxy for population immunity built up in the previous season’s epidemic, which was defined as the mean incidence over $t–7$ to $t–18$ (requiring $\geq 9$ of 12 months observed) and its square to allow for nonlinearity.
   - *Pre-exposure incidence* to capture whether an epidemic was already underway before a storm arrived, which was defined as incidence at $t–5$ and its square.
   - *Interaction* to allow recent transmission to vary due to prior season or pre-exposure immunity, which was defined as the product of both above terms and their squares.

We find no evidence of susceptibility confounding or modifying our estimates following the three tests outlined above. Future storms did not predict current dengue (**Fig. S14**), and the lagged-incidence terms, alone or interacted, left both responses unchanged (**Fig. S12**).

(2) **Dengue susceptibility as an effect modifier.** Our main model estimates a single response curve for wind and rain, which is a pooled response averaged across all units in our sample. If susceptibility modified the response, we would expect response curves to differ between places where more or fewer people are susceptible. In our sample, there is variation in long-run baseline incidence (a proxy for transmission levels) (**Fig. S27**), and these differences may affect population susceptibility. We interact each unit’s baseline incidence with the wind and rain response and test whether the shape changes significantly using permutation tests (see **Heterogeneity analysis**), shuffling means across countries and territories and unit-level deviations within them. We find no evidence that susceptibility (as proxied via long-run baseline incidence) modifies either the rain or wind response (**Fig. S11**).

#### *Pre-trends check*

As a placebo test, we added leads of wind and rainfall exposure (months $t+1$ to $t+6$) to the main model to test if future exposure predicted current dengue cases (**Fig. S14**). Non-zero leads would suggest pre-existing trends or confounding by time-varying factors (e.g., ENSO, temperature, dengue susceptibility) correlated with storm occurrence. We found that wind and rain leads were both indistinguishable from zero ($p = 0.91$ and $p = 0.33$, respectively), and the post-exposure responses were unchanged by their inclusion. A few individual rainfall leads were significant, most consistently in the month before exposure. This might reflect noise in lag-specific estimates, but also is consistent with the seasonal timing of rainfall, in that heavy rain next month indicates a location that is already in its rainy season. This is consistent with the majority of storms occurring during the rainy season in our sample (84% of storms occurred within a unit’s six wettest months).

#### *Leave-one-out sensitivity analysis*

To test if one country or territory was driving the shape of our response curve, we conducted a leave-one-country-out analysis, where we re-estimated the main model 30 times but omitted one country or territory at a time. No single held out country or territory significantly changed the shape of the relationship, and the rain response remained significant in all leave-one-out fits (**Fig. S13**). However, the magnitude of the wind response above Category 3 was sensitive to a single TC exposure in mainland China. Specifically, excluding the 2014 Typhoon Rammasun (Category 4) roughly halved the estimated effect at the highest wind speeds, which may be due to this particular exposure preceding one of mainland China’s largest dengue outbreaks. Previous research has linked Typhoon Rammasun to this outbreak due to increased mosquito dispersal and increasing human-mosquito contact, combining mark–release–recapture experiments with SEIR modeling to estimate that *Aedes albopictus* maximum flight distance increased by 63.0% and human–mosquito contact rate by 30.1% (*15*). This suggests that our results reflect a real effect of the TC, while also underscoring that high-intensity exposures were rare in our sample, and thus, the upper tail of the wind response was sensitive to individual events.

### ***Wind-rain interaction***

Our main model treats the wind and rain responses as additive on the log scale. We allow a storm's net effect to depend on background rainfall conditions through the total rainfall response, but we assume that the wind response is the same at any rainfall level. To test whether the wind response itself changes with rainfall, we interacted monthly maximum wind speed with storm-month total rainfall at each lag. We tested the significance of the interaction with a permutation test that shuffled each storm's mean TC-month rainfall across storms within the same country or territory (199 permutations). Wind effects were larger in drier storm months and smaller in wetter ones ($p = 0.010$; **Fig. S15A**) than in the additive model. However, the two models gave similar storm-level results: attributable cases per storm were strongly correlated (Spearman $\rho = 0.74$; **Fig. S15B**), and mean attributable cases per storm were −66 (95% CI: −202 to 110) under the interaction model and −25 (−166 to 165) under the additive model. The main difference was that the interaction widened the range of effects at observed exposures, with larger increases in dry background months and larger decreases in wet ones (**Fig. S15C**). We chose to keep the main model specification as additive to represent the average effect.

### Use of generative AI tools

We used Anthropic’s Claude Code (Opus 4.5, 4.6, 5, and 5.5 as well as Sonnet 4.6 and 5) and Microsoft/GitHub Copilot for assistance in drafting and refining code as well as for language editing to improve manuscript clarity.

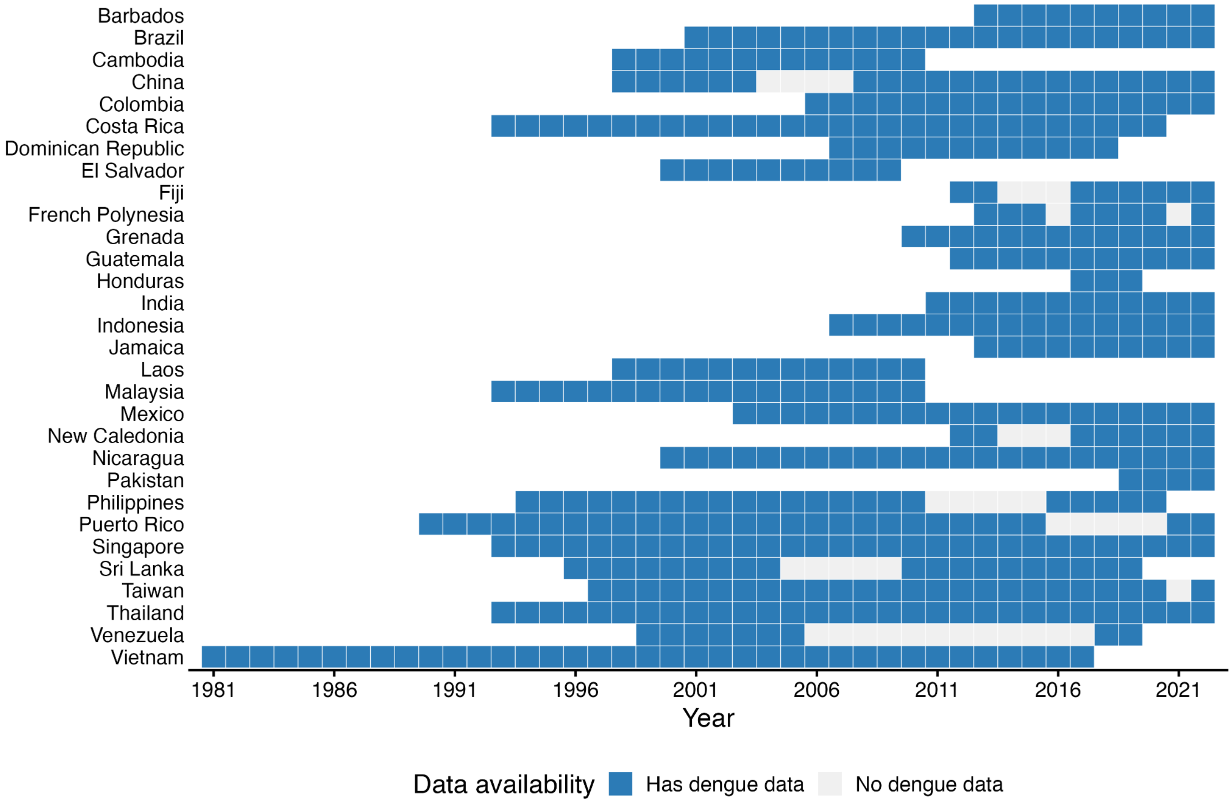


**Fig. S1. Dengue case data availability by year and jurisdiction in the sample.** The analysis sample has over 12.3 million reported dengue cases across 254,655 unit-months in 1,906 administrative units (1,432 ADM2, 467 ADM1, and 7 national-level units) in 30 countries and territories, between 1981–2022. Vietnam had the most years of case data at 37 (1981–2017), while Honduras had the fewest at three (2017–2019). Across all 30 countries and territories, the median was 14.5 years of dengue case data per country or territory. Several countries and territories had gaps in their time series where reporting stopped altogether or years were dropped in the data cleaning process due to other factors (e.g., missingness or all units reported as 0 in settings where this was unlikely).

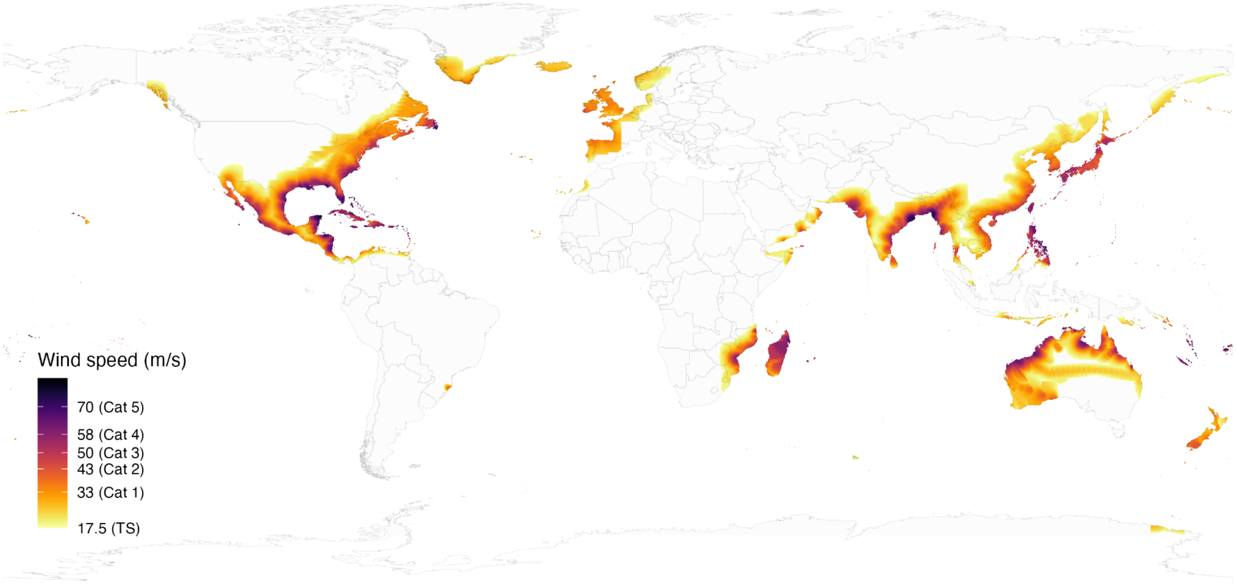


**Fig. S2. Global distribution of tropical cyclone exposure shown as maximum wind speed (m/s) between 1981-2022.** Each land pixel (~10 km) is colored by the highest TC wind speed (m/s) it experienced in any month over our sample period. Color bar labels mark the Saffir–Simpson thresholds.

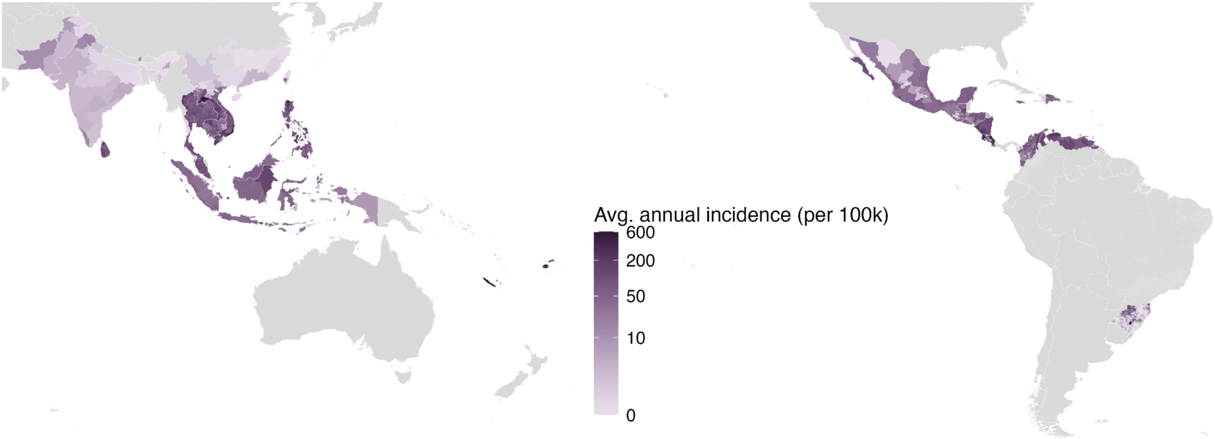


**Fig. S3. Distribution of average annual dengue incidence across the 30 countries and territories included in our sample.** Colors show each unit's mean annual dengue incidence (cases per 100,000 people), calculated by summing monthly incidence within each calendar year and averaging across all years with reported data for that unit. Units are ADM0, ADM1, or ADM2-level, depending on the resolution of each country or territory's surveillance data. Grey areas are not included in the analysis sample.

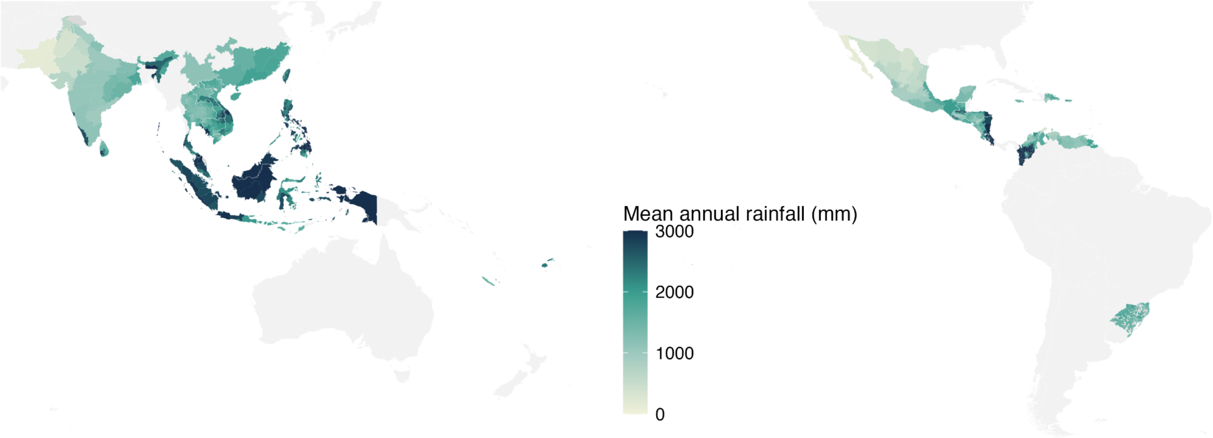


**Fig. S4. Distribution of average annual precipitation across the 30 countries and territories included in our sample.** Colors show each unit's mean precipitation (mm) calculated by summing monthly precipitation within each calendar year and averaging across all years between 1981-2022. Units are ADM0, ADM1, or ADM2-level, depending on the resolution of each country or territory's surveillance data. Grey areas are not included in the analysis sample.

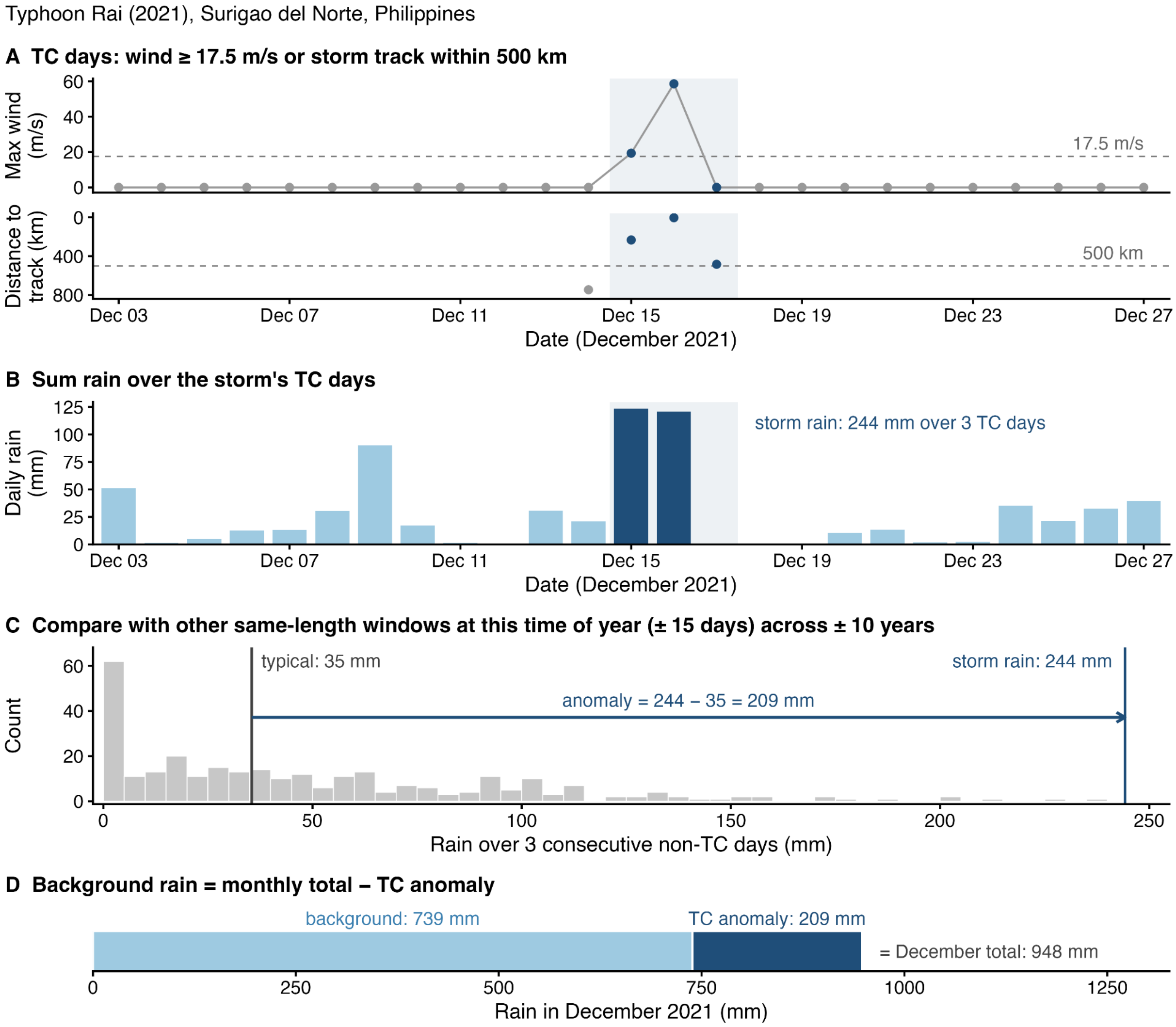


**Fig. S5. Schematic showing our approach to constructing the TC rain anomaly and background rain, illustrated for Typhoon Rai, Philippines.** **(A)** A day is classified as a TC day if the unit's maximum wind speed is ≥17.5 m/s or if the storm track passes within 500 km of the unit boundary. Shaded band indicates the days classified as TC-exposed based on these thresholds. Dashed lines mark the wind and distance thresholds. **(B)** Daily rainfall is summed over the TC days to give the storm rain (dark blue bars, TC days; light blue bars, non-TC days). **(C)** Total TC rain (summed daily rain across storm days) is compared with rainfall summed over every run of the same number of consecutive non-TC days beginning within ±15 days of the storm's first TC day, across ±10 years (grey histogram). The TC rain anomaly is the storm’s total rain minus the median of these non-TC sums. **(D)** Background rain is the month's total rainfall (sum of all TC-attributable and non-TC daily rainfall) minus the constructed TC rain anomaly. In months with more than one storm, each storm's anomaly is summed together and then subtracted from total monthly rain to get background rain.

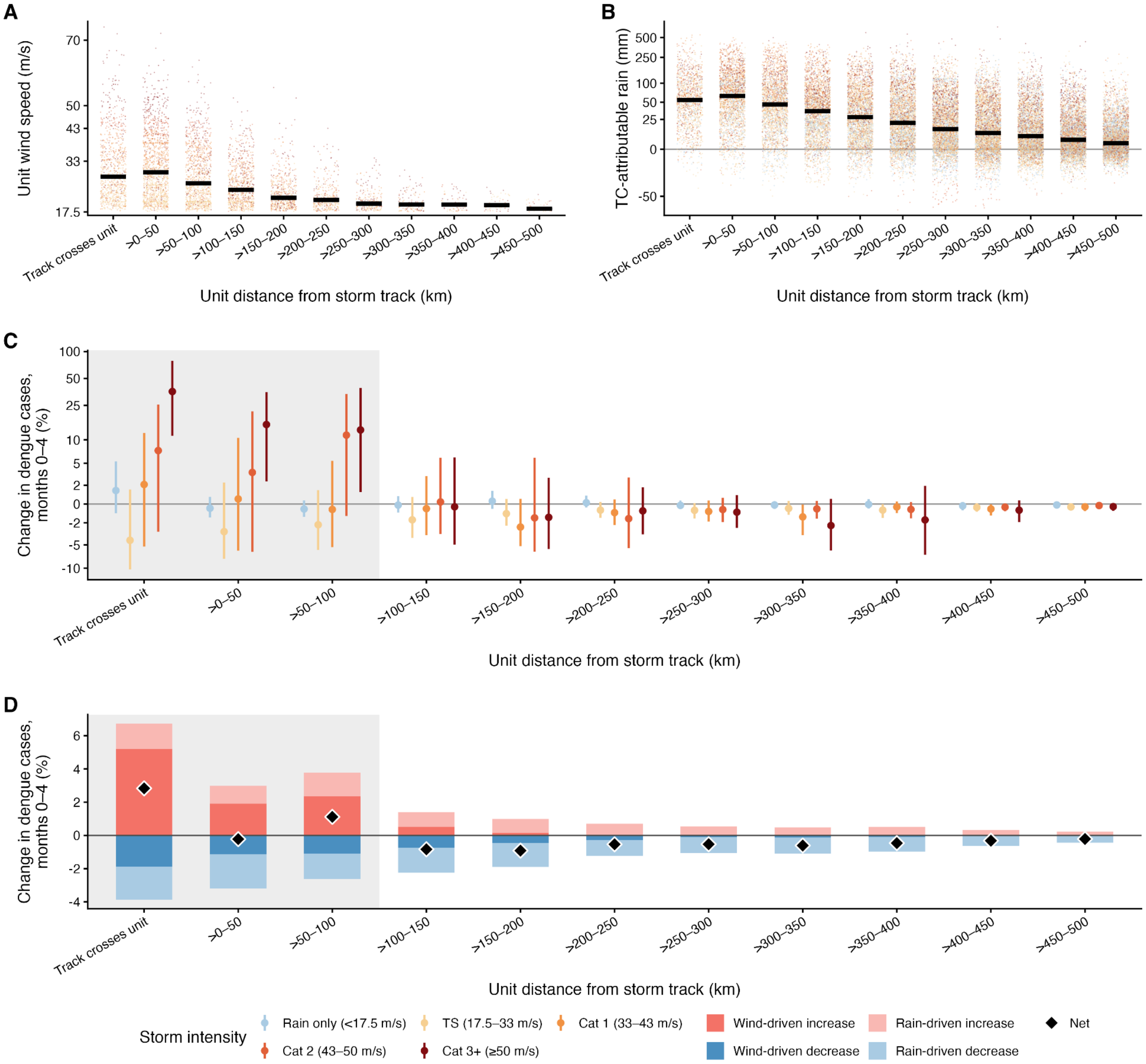


**Fig. S6. Differences in the spatial extent of TC wind and rain effects by distance from the storm track.** Each unit-storm exposure is grouped by how close the storm track came to the unit boundary (x-axis) and by the storm's intensity (color), ranging from rain-only to Category 3+ exposures. Color is shared across panels (**A-D**), and grey shading in **(C-D)** indicate units within 100km of the storm track. **(A)** Distribution of maximum wind speed experienced by each unit for tropical storm force winds and above (≥17.5 m/s) by distance bands. **(B)** Distribution of TC-attributable rain for all exposures. In **(A)** and **(B)**, each point is one unit-storm exposure, and black bars show the median in each band. **(C)** Percent change in dengue cases over the exposure month and four following months for each distance band and storm intensity, relative to no storm. Vertical lines show 95% confidence intervals that account for both model coefficient uncertainty and variation across storms. Estimates are omitted for any combination of distance band and storm intensity with fewer than five storms. The y-axis is on a pseudo-log scale. **(D)** Change in dengue cases over months 0–4 by distance band, colored by whether wind or rain drove increases or decreases. Diamonds show each band's net change in dengue cases.

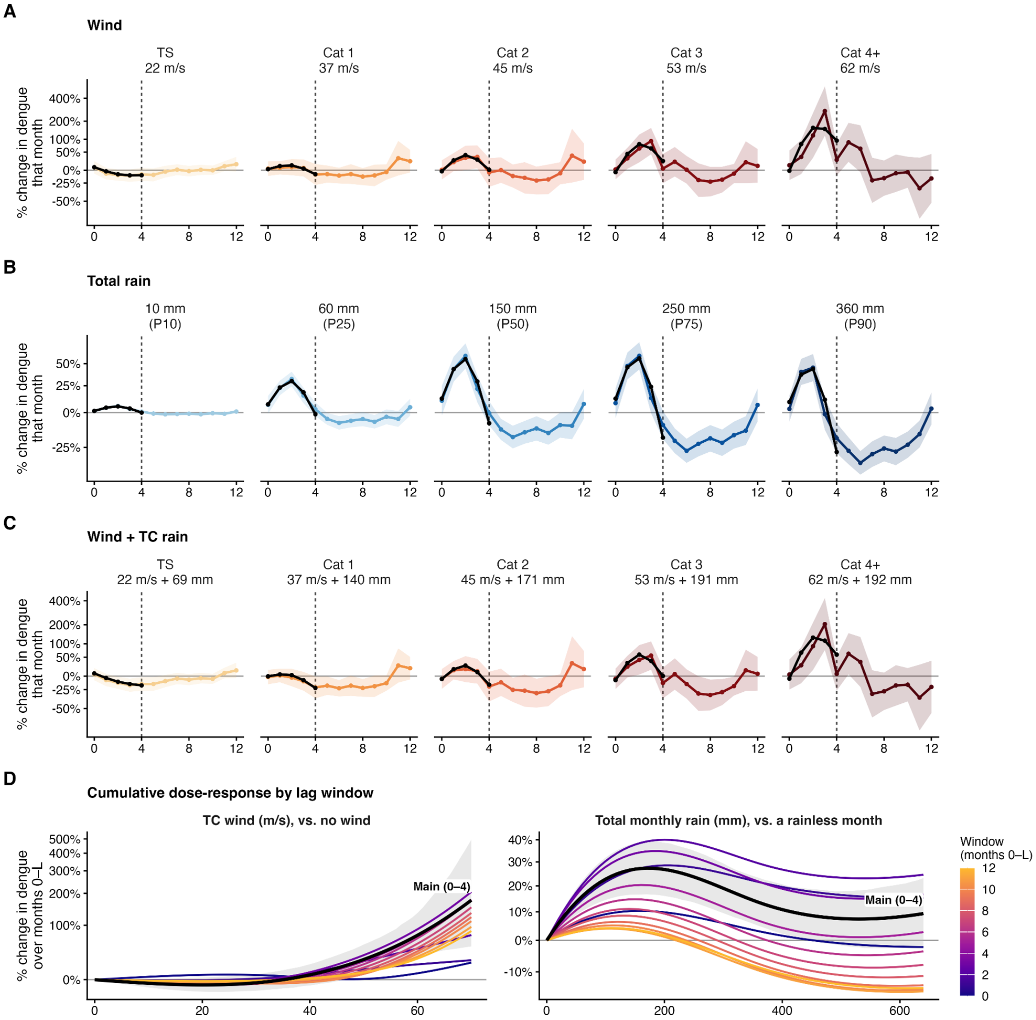


**Fig. S7. Lag-specific effects and cumulative response across different lag lengths.** Shaded bands in **A-C** are the 95% confidence intervals from a model that extends the main specification to 12 lags and estimates each lag freely (one coefficient per lag), but retains the main model's exposure splines, fixed effects, and space-time Conley standard errors. Solid black lines in **A–C** show the lag-specific or cumulative response to the main model specification (lags 0–4). Dashed vertical lines mark the main model's final lag (month 4). **(A)** Percent change in monthly dengue incidence at each lag (0–12 months) after exposure to the median wind speed within each Saffir-Simpson storm category, relative to no wind exposure. **(B)** Percent change in monthly dengue incidence at each lag (0–12 months) after exposure to the different percentiles (10-90th) of the rainfall distribution relative to a month with no rain exposure. **(C)** Percent change in monthly dengue incidence at each lag (0–12 months) after a typical storm of each category, combining the category's median wind speed and median TC rainfall, compared with the same month without the storm. Storm rainfall is added to the sample median of 200 mm of background rainfall. **(D)** The average percent change in monthly dengue incidence over months 0 to L for each increasing lag window. Response curves are shown for both TC wind and total monthly rainfall. The black line and grey band show the 0–4 window, matching the main model specification for lag length. Y-axes are on a log scale for **A-C**.

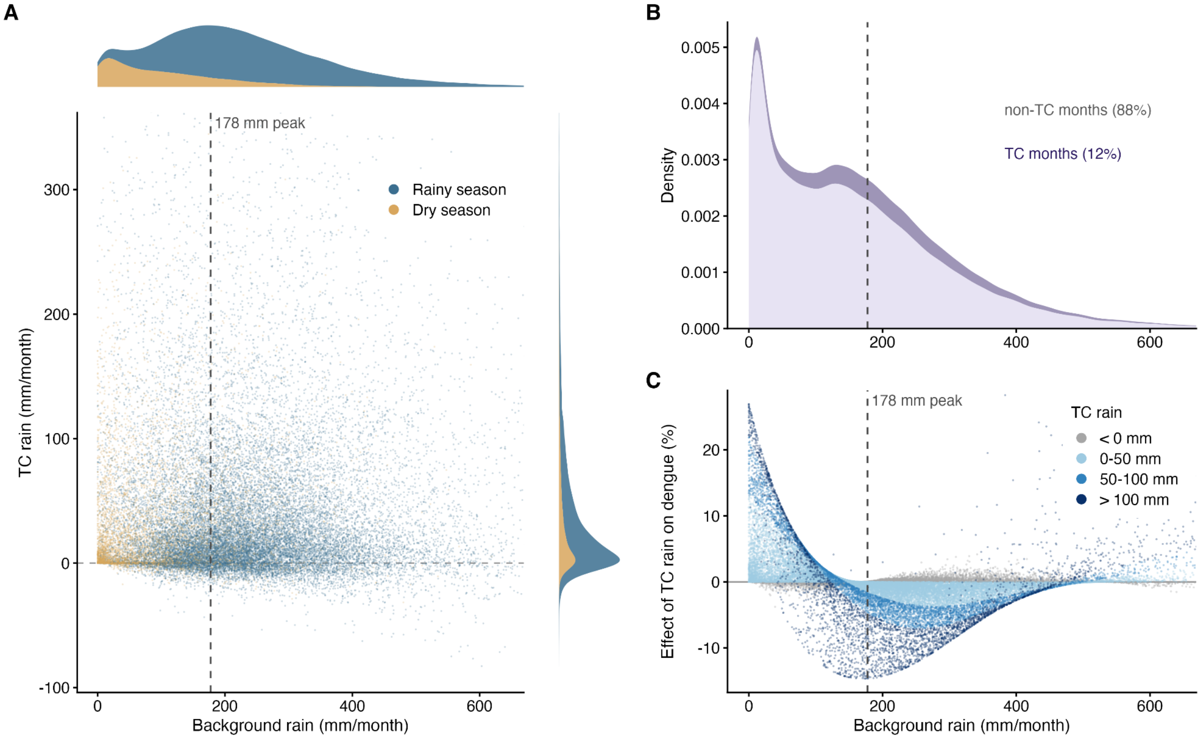


**Fig. S8. The relationship between TC-attributable rain, background rain, and the effect of TC rain on dengue in TC-exposed months. (A)** TC-attributable rain versus background rain for each TC exposed unit-month in our sample, colored by whether a unit-month occurred during the rainy (blue) or dry (yellow) seasons. Histograms show the distribution of background rain or TC-attributable rain and are also colored by dry or wet season. **(B)** Distribution of total monthly rainfall showing the difference between TC months (darker purple) and non-TC months (lighter purple). Background rainfall in non-TC months is equal to the total monthly rainfall, while TC-months comprise a combination of TC rain and background rain. TCs add rain across the full distribution. **(C)** Effect of TC-attributable rain on dengue incidence (% change over the exposure month and four following months) versus background rain for each TC-exposed unit-month, colored by the amount of TC-attributable rain a storm brought. TC-attributable rain increases dengue in months well below the peak of the total rainfall response and decreases it in months just below, at, or above the peak. In all panels, the dashed line marks the 178 mm peak of the total rainfall response **(Fig. 2B**), and axes are truncated at the 99th percentile.

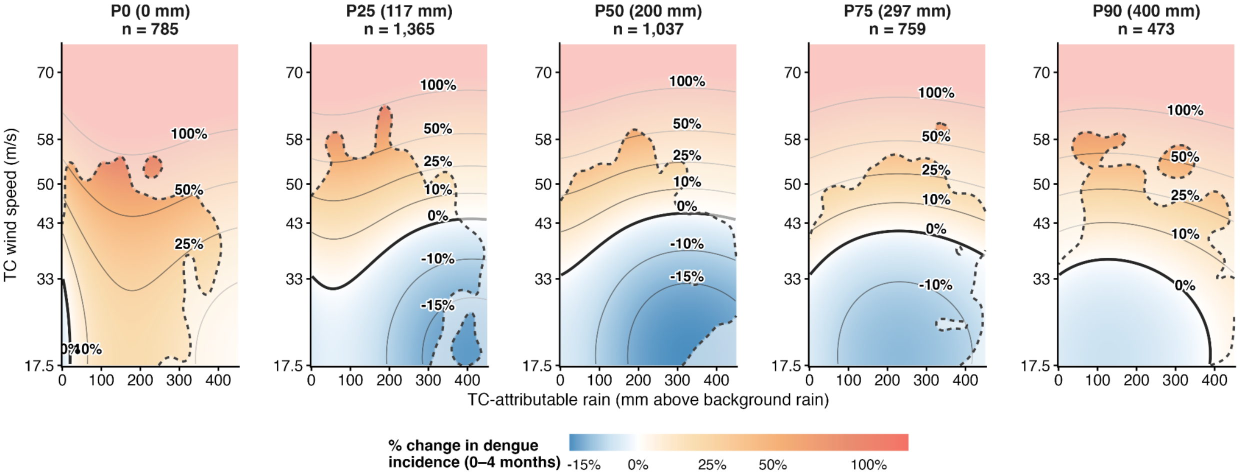


**Fig. S9. Joint effect of TC wind and rain combinations at different background rain levels in the same month that a TC hits.** Background rain levels from 0 mm to 90th percentile (400 mm) are shown to demonstrate how dengue incidence responds when background conditions in a storm month were drier or wetter when a TC hit. Dashed lines enclose the wind-rain combinations containing 99% of TC exposures at each background rain level, and the surface outside this region is faded to indicate no or limited data support (so the predicted effects are extrapolations for these exposure combinations). In storm months with no background rain, dengue incidence increases across nearly all wind–rain combinations. From the 25th percentile of background rain conditions (117 mm) and up, dengue incidence increases across all levels of TC-attributable rain, but only when wind speed is above upper Category 2 strength winds (46 m/s); below this, TC-attributable rain lowers incidence. The largest decreases occur when TC-attributable rain pushes total monthly rain to just past the peak of the rainfall response (178 mm), where the declines are steepest.

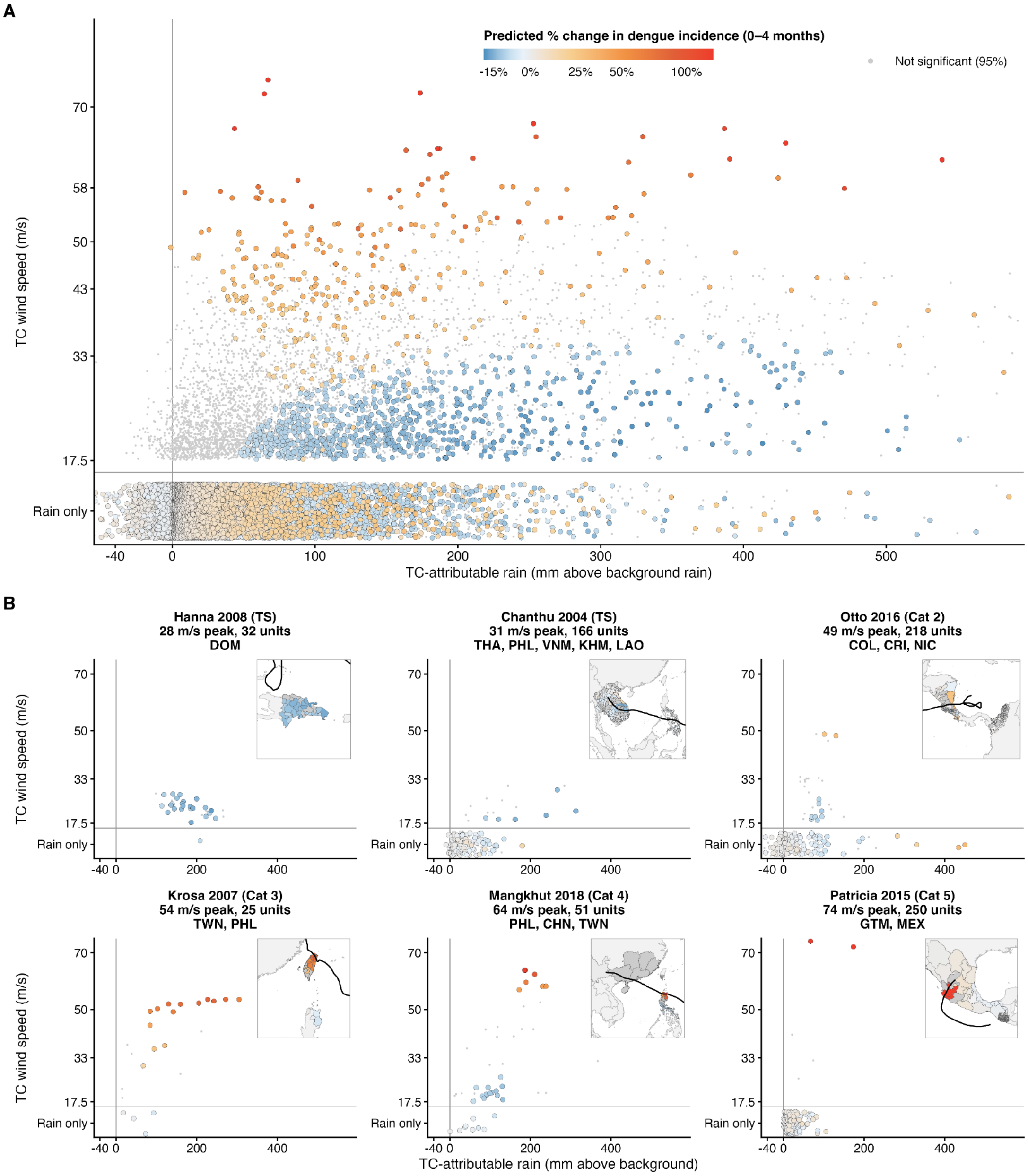


**Fig. S10. Observed combinations of exposures of TC wind and TC rain at their background rain conditions.** Color is shared across panels, where exposures are colored by their predicted percent change in dengue incidence, while units in grey were exposed but experienced no significant dengue response. **(A)** Predicted change in dengue incidence at each TC-exposed unit-month given their combination of cyclone exposure (wind and rain levels) and background rain conditions. Some exposures are rain-only because the unit did not experience cyclone-force winds but was within 500 km of a storm that had wind speeds $\geq$ 17.5m/s. **(B)** Unit-months from six storms spanning the observed range of wind and TC rain, ordered by increasing wind speed. Insets map each exposed unit represented on the scatter and are colored by the percent change in incidence, with the storm track shown in black.

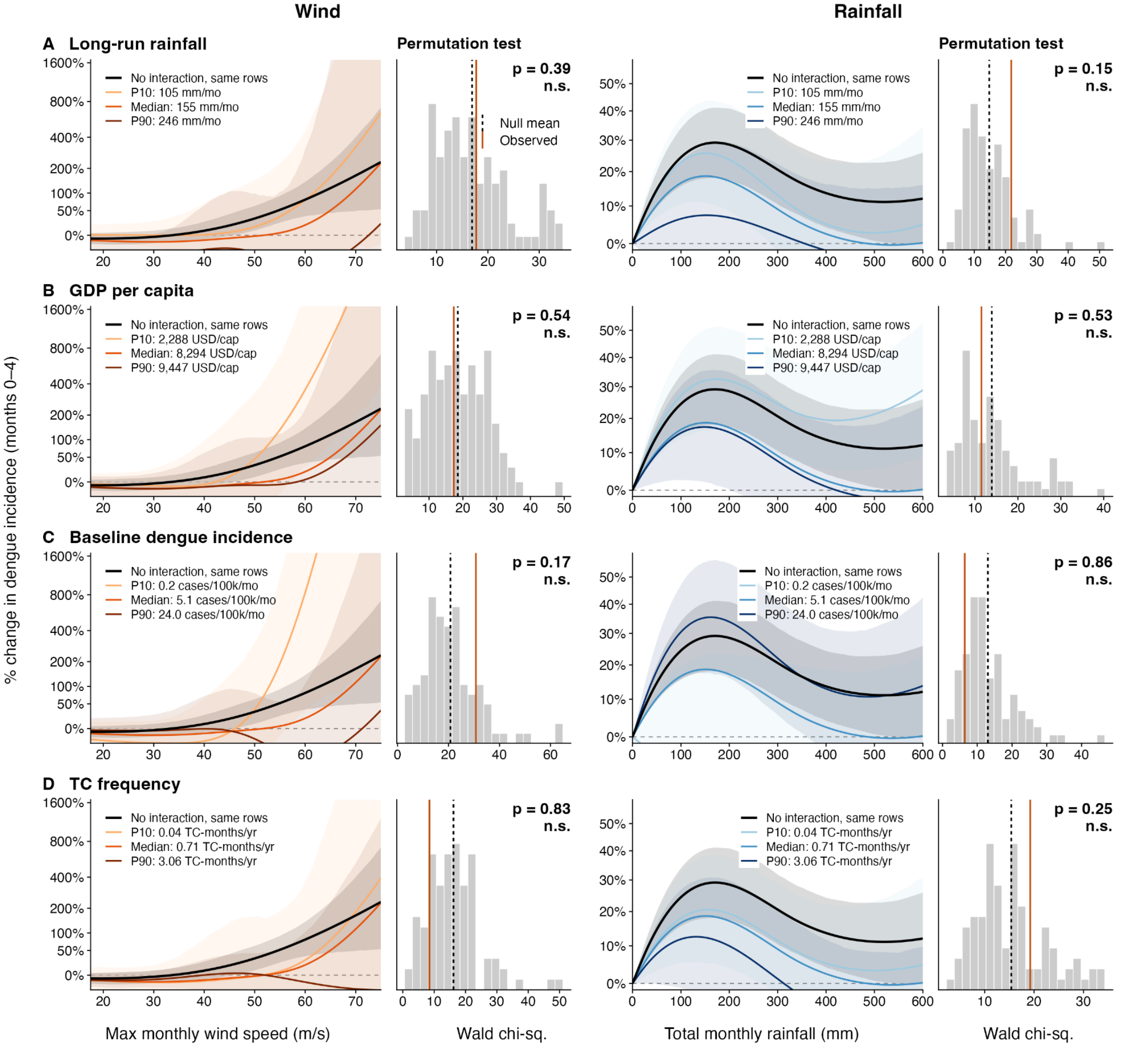



**Fig. S11. Assessing heterogeneity of response curves to location-specific moderators.** Each row (**A–D**) shows one moderator: **(A)** long-run rainfall, **(B)** GDP per capita, **(C)** baseline dengue incidence and **(D)** TC exposure frequency. Curves give the percent change in dengue incidence over months 0–4 for maximum monthly TC wind speed (left) and total monthly rainfall (right), relative to no exposure (corresponding to **Fig 2** in the main text). The curves come from a single joint model in which both crossbases interact with all four moderators at once. Curves are colored by the percentile they are evaluated at, which include the 10th, median, and 90th percentile of a given moderator, while the other three moderators were held at their medians. Shaded bands are 95% confidence intervals for the 10th- and 90th-percentile curves. The black curves show the same model without interactions, fit to the same observations. Histograms show the permutation distribution of the Wald statistic testing that the moderator's interaction coefficients are jointly zero for that exposure. Each permutation reshuffles the moderator's country means across countries and territories and its unit-level deviations within them. The solid line marks the observed Wald statistic and the dashed line the mean of the permutation distribution, with p-values shown in each panel. No moderator significantly changed either response (all $p \geq 0.15$). **Fig. S27** shows moderator distributions.

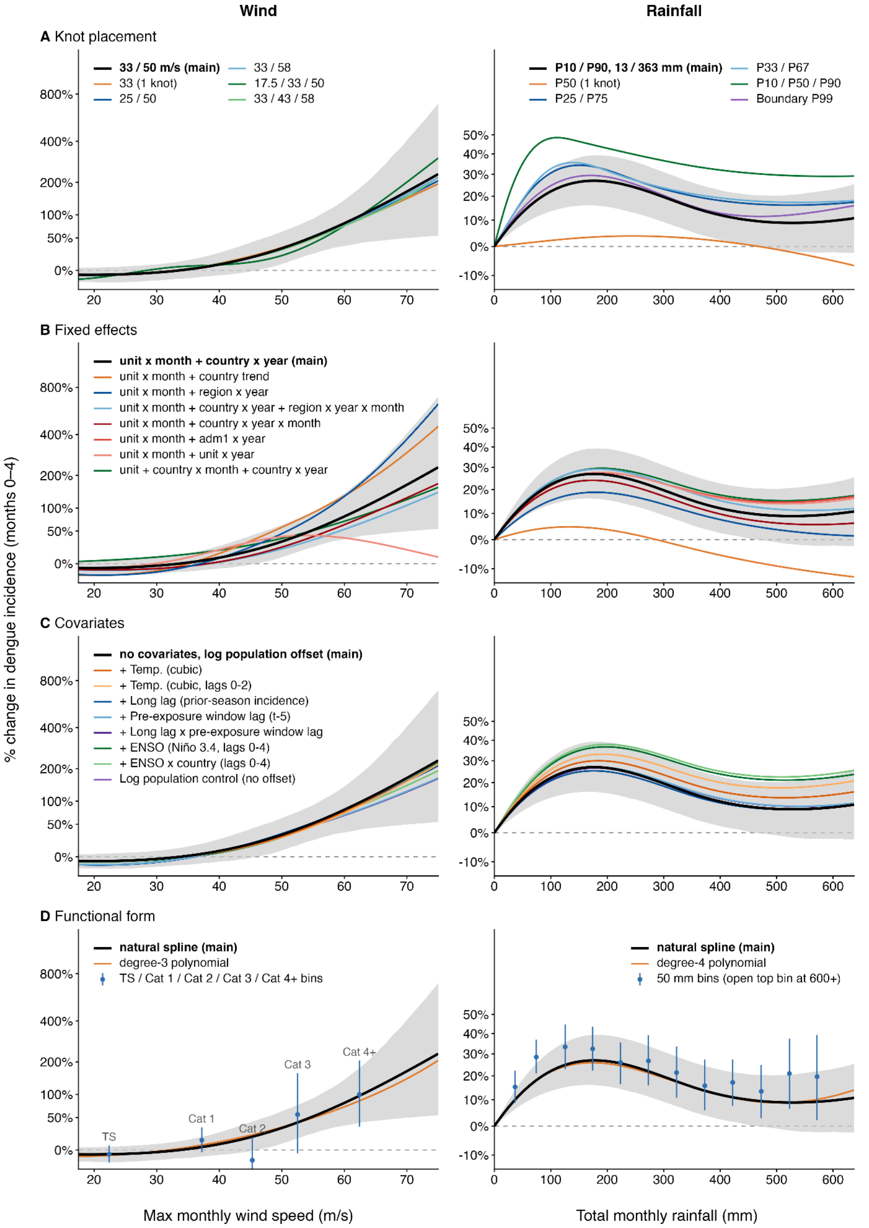


**Fig. S12. Robustness to different model specifications for wind and rain.** Percent change in dengue incidence over months 0–4 for maximum TC wind speed (left) and total monthly rainfall (right), re-estimated under alternative specifications of **(A)** knot placement in the exposure crossbases, **(B)** fixed-effects structure, **(C)** covariates (concurrent and lagged temperature, the Niño 3.4 ENSO index, lagged dengue incidence) and population handling (a log-population control replacing the offset), and **(D)** functional form of exposure (binned and polynomial terms instead of natural splines). Black lines and grey shading show the main model and its 95% confidence interval (space-time Conley standard errors, 500 km × 12 months); colored lines show each alternative specification. In **D**, binned estimates are shown with 95% confidence intervals clustered from the same Conley estimator, re-referenced to the main curve at the reference bin (wind < 17.5 m/s; rain < 25 mm). Wind and rain responses are largely consistent across specifications, with the four largest differences discussed in **SI Methods**.

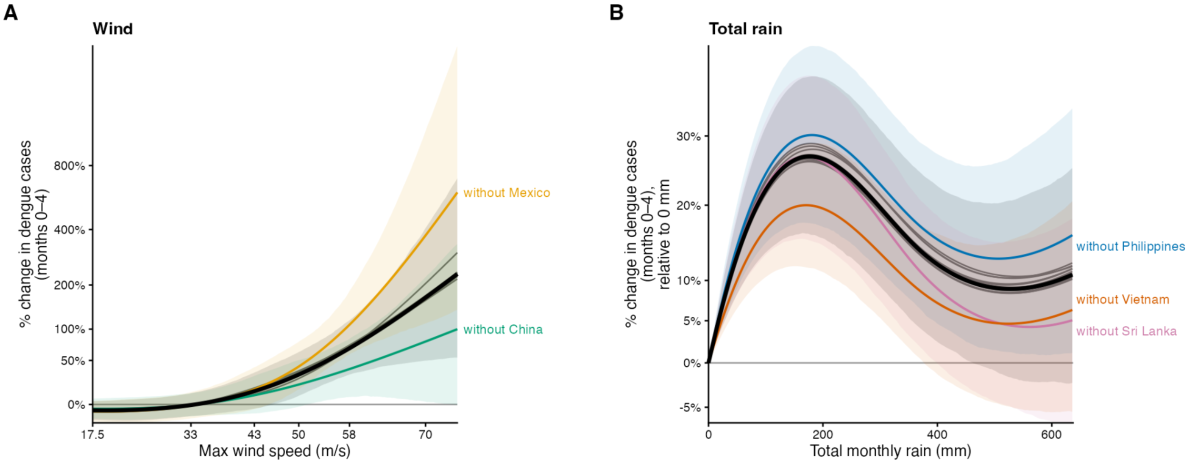


**Fig. S13. Assessing the stability of the response curves to leave-one-out estimation.** The main model was re-estimated 30 times, omitting one TC-exposed country or territory each time. Curves show the % change in dengue incidence over months 0–4 for **(A)** maximum TC wind speed, relative to no wind; and **(B)** total monthly rain, relative to 0 mm (corresponding to **Fig 2** in the main text). The thick black line and grey band show the full-sample estimate and its 95% confidence interval (space-time Conley standard errors). Thin grey lines show each leave-one-out fit, most of which overlap the full-sample curve closely enough that they are indistinguishable from the main curve. The curves that differ the most from the main curve are colored with their 95% confidence intervals shaded in the same color. Omitting mainland China produced the largest change in the wind curve, flattening the response at high wind speeds without changing its shape. See **SI Methods** for discussion on the countries that differ the most from the main curve.

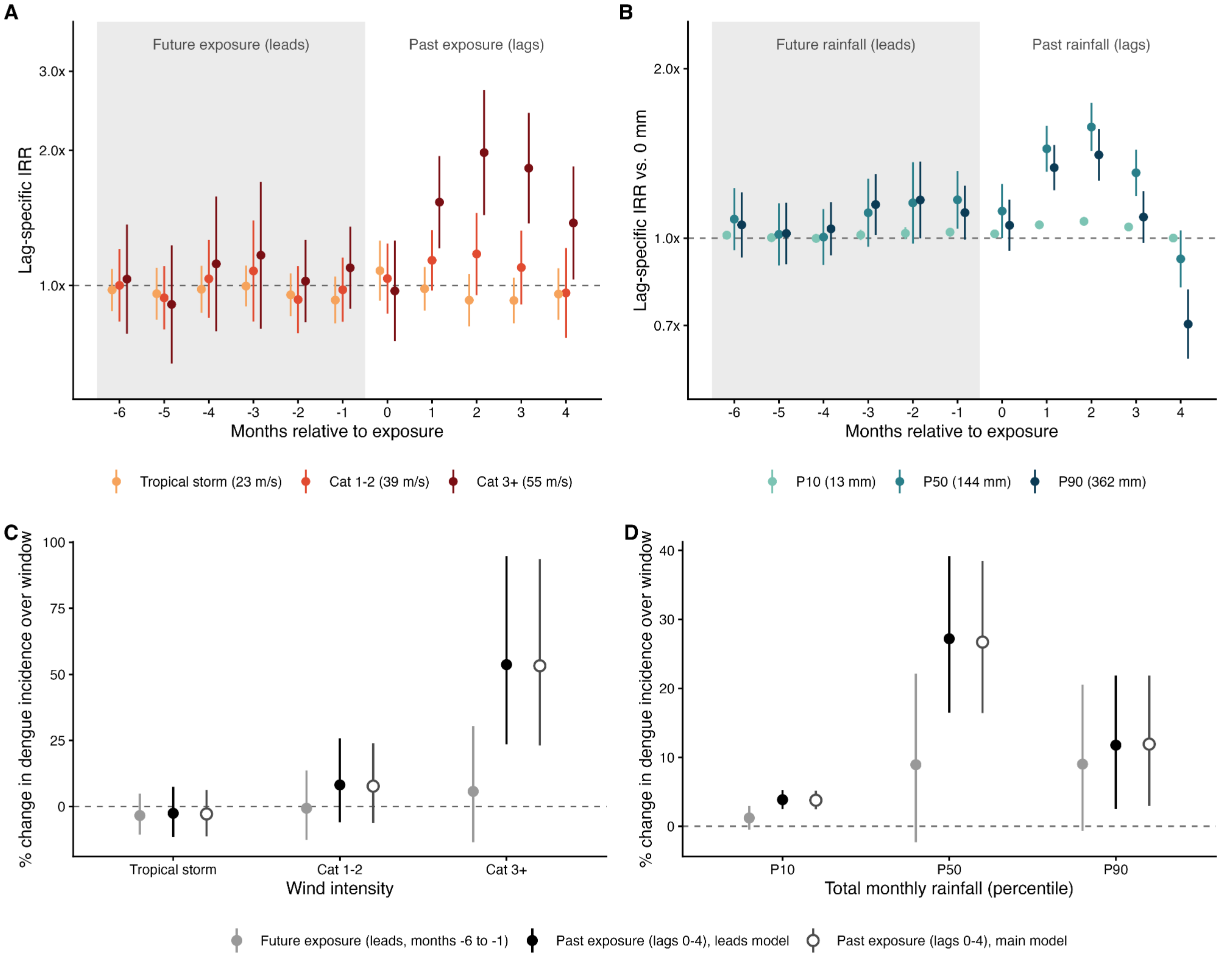


**Fig. S14. Leads (pre-trend) test of the main model.** The main model was re-estimated with separate TC wind and total rain terms for 6 months after the outcome month (leads) alongside the main model specification that includes 4 months of lags. Leads pair dengue in month $t$ with exposure in a future month (e.g., $t + 1$). **(A)** Lag-specific IRRs for wind evaluated at the mean level of different TC wind exposure levels relative to no wind (tropical storms at 23 m/s, Cat 1-2 at 39 m/s, and Cat 3+ at 55 m/s). All pre-trends for wind are non-significant, indicating that future storms do not impact current dengue (joint Wald test, $p = 0.91$). **(B)** Lag-specific IRRs for total rainfall evaluated at the mean level of different exposure levels across the rainfall distribution relative to no rain (10th, 50th, and 90th which are 13, 144, and 362 mm, respectively). Three individual leads are significant: month −1 at the 10th and 50th percentiles and month −3 at the 90th percentile. The rain leads are jointly non-significant ($p = 0.33$). **(C)** and **(D)** percent change in dengue incidence summed over lead and lag lengths for different exposure levels of wind and rain respectively. The grey point is a placebo test, showing the outcome summed over the 6 months of leads and should be null since a TC should not predict dengue before it arrives. The black dot is the main model specification with leads to test if the main model coefficients hold with the inclusion of leads. The white dot is the main model specification (no leads). Specifications that include leads do not significantly differ from the main model, indicating that future storms do not carry any signal that the model attributes to past storms. In aggregated form, all pretrends are non-significant.

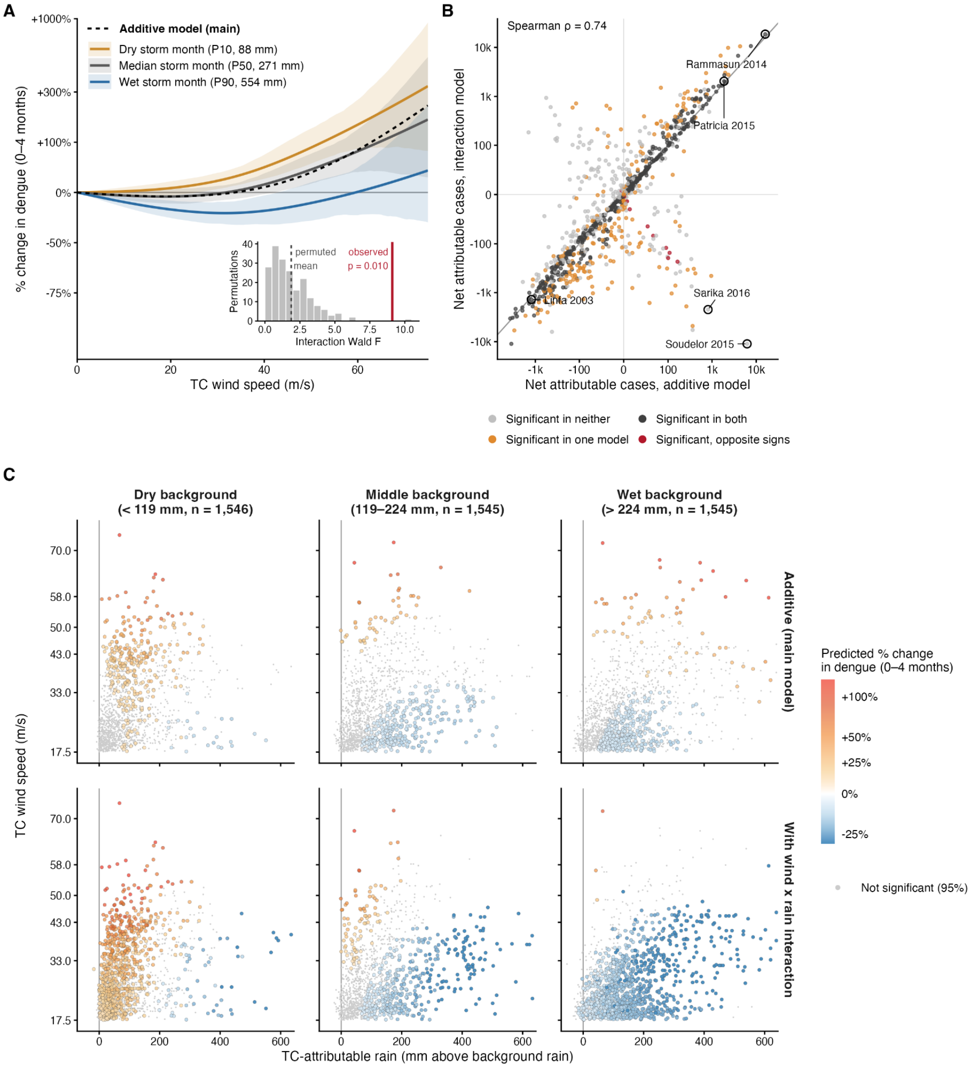


**Fig. S15. Allowing the wind response to vary with storm-month rainfall. (A)** Percent change in dengue incidence over months 0–4 by maximum wind speed evaluated at the 10th, 50th and 90th percentiles of total storm-month rainfall (88, 271, and 554 mm, respectively) under the interaction model with 95% CIs (space-time Conley). Inset shows the permutation distribution of the Wald statistic for the interaction coefficients (199 storm-level permutations), p-value = 0.010. **(B)** Net attributable cases per storm under the additive versus the interaction model colored by significance. Storms share the same sign 86% of the time, and net attribution is strongly correlated across models (Spearman $\rho = 0.74$). **(C)** Predicted percent change in dengue incidence in each exposed unit at observed combinations of exposure for TC-wind exposure and TC-attributable rain in each background rain terciles (<119, 119–224, >224 mm) under each model. The interaction model predicts larger increases in dry conditions and larger decreases in wet conditions than the additive model.

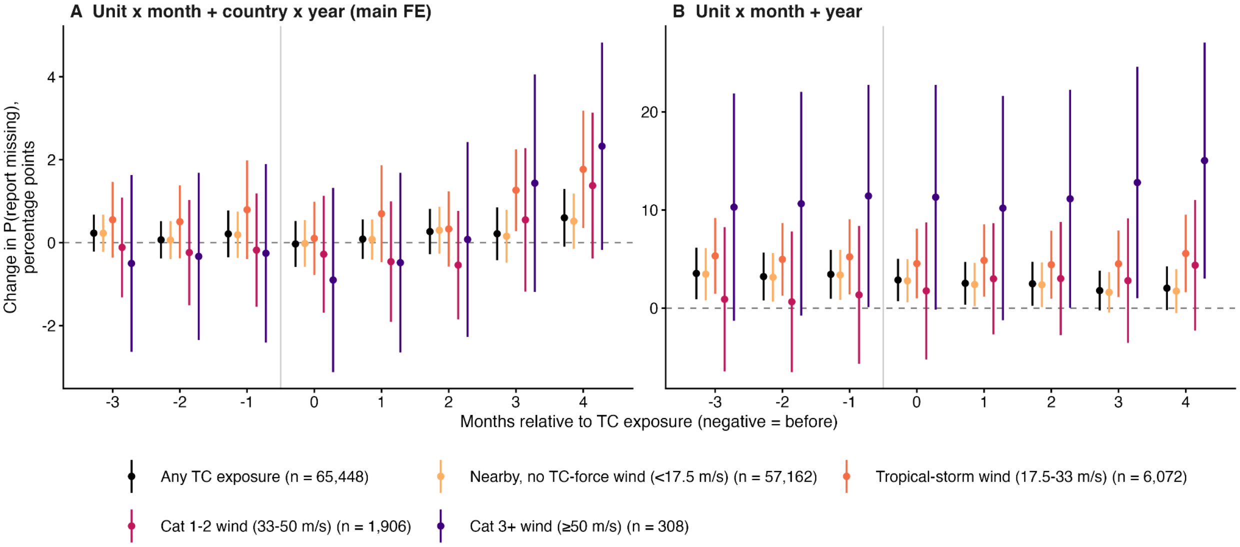


**Fig. S16. Testing for reporting dropout after TC exposure.** Change in the probability that a unit-month's dengue case data is missing (percentage points) in the 3 months before through 4 months after TC exposure, estimated from linear probability models (**Eqns. 8**). Colors indicate different intensities of exposure, assigned by the maximum sustained wind of the unit-month's dominant storm. Points show estimates and bars 95% confidence intervals from the space-time Conley estimator (500 km, 12 months). The grey vertical line separates leads (placebo) from lags. **(A)** Main-model fixed effects (unit-by-calendar month and country-by-year). Under the main fixed effects, joint Wald tests show no post-exposure change in missingness (any exposure, $p = 0.66$; intensity tiers, $p \geq 0.13$) and no pre-exposure change ($p \geq 0.49$). Lags 3 and 4 for tropical storm strength exposures show small significant effects (1.3 and 1.8 percentage points; baseline missingness 29.7%), but neither remains significant after Bonferroni correction for the five lags tested (threshold $p < 0.01$). **(B)** Country-by-year fixed effects replaced by year fixed effects, allowing whole-country reporting dropouts to affect exposure. Under year fixed effects, exposed unit-months are more likely to be missing by a similar amount before and after exposure, suggesting persistent differences in reporting between frequently and less frequently exposed locations rather than storm-induced dropout.

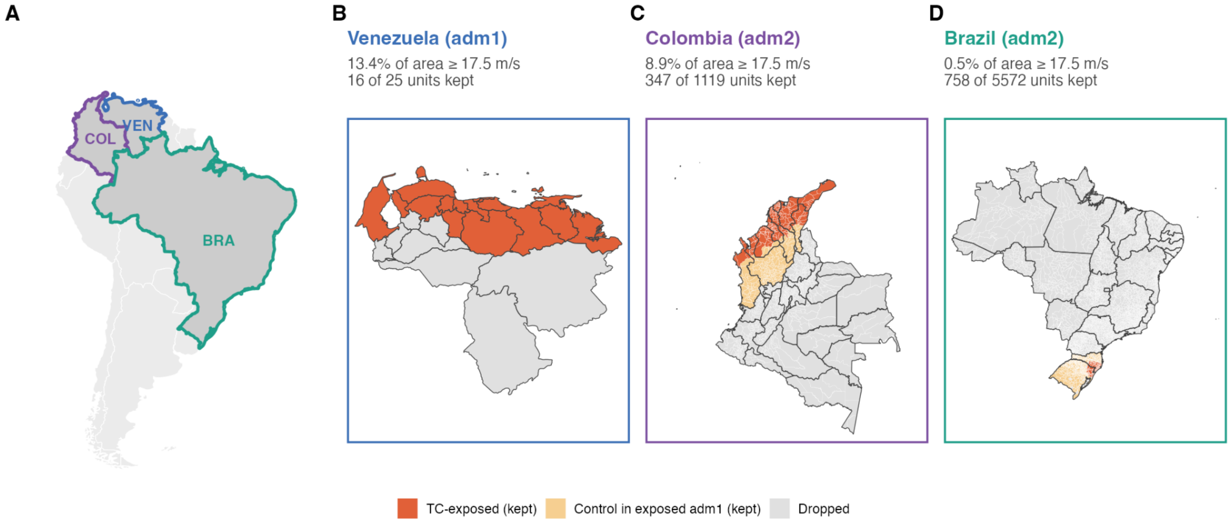


**Fig. S17. Control unit selection within large countries with localized tropical cyclone exposure.** Depending on the spatial scale of the administrative units (ADM1 vs ADM2), different decision rules to keep units within a country are employed. Colors in **B-D** indicate which units were kept in sample either because they were TC exposed or were reasonable controls, while grey indicates which units were determined to be unreasonable controls given lack of TC exposure. **(A)** The three expansive countries in our sample meeting this criterion, in which less than 20% of total national land area was ever exposed to tropical cyclones. **(B)** For Venezuela, where dengue surveillance data were recorded at the ADM1 level, all cyclone-exposed ADM1 units were retained while never-exposed units were excluded. **(C)** and **(D)** For both Colombia and Brazil, dengue case data was at the ADM2 level, all ADM2 units located within an exposed ADM1 boundary were retained, while ADM2 units within entirely unexposed ADM1 regions were dropped.

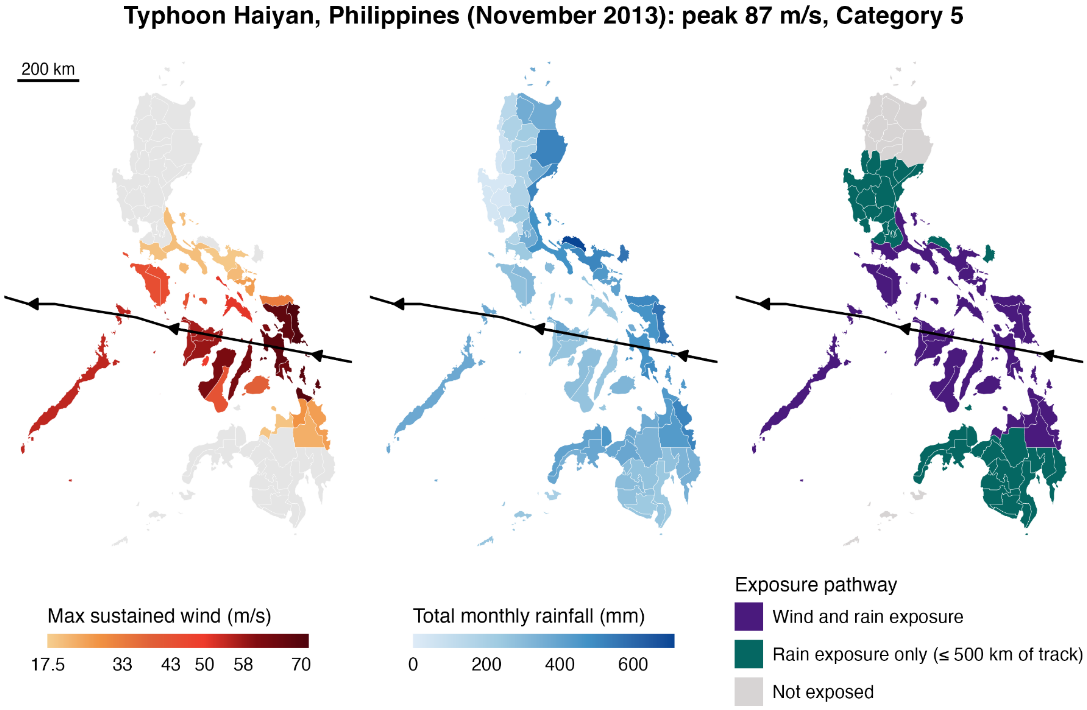


**Fig. S18. Example from Typhoon Haiyan showing exposure classification using both a wind speed and distance threshold.** Subnational units may be affected by cyclone-force winds, anomalous rainfall, or both. Here we show (1) which units experience wind speed exposures above 17.5 m/s (tropical storm threshold); (2) the total rainfall each unit received across the Philippines during the storm month, and (3) which units ultimately are classified as exposed using the thresholds we defined. Wind exposures are from the modeled wind fields from Jing et al., 2024; rain exposures are taken from CHIRPS (see **SI Methods**).

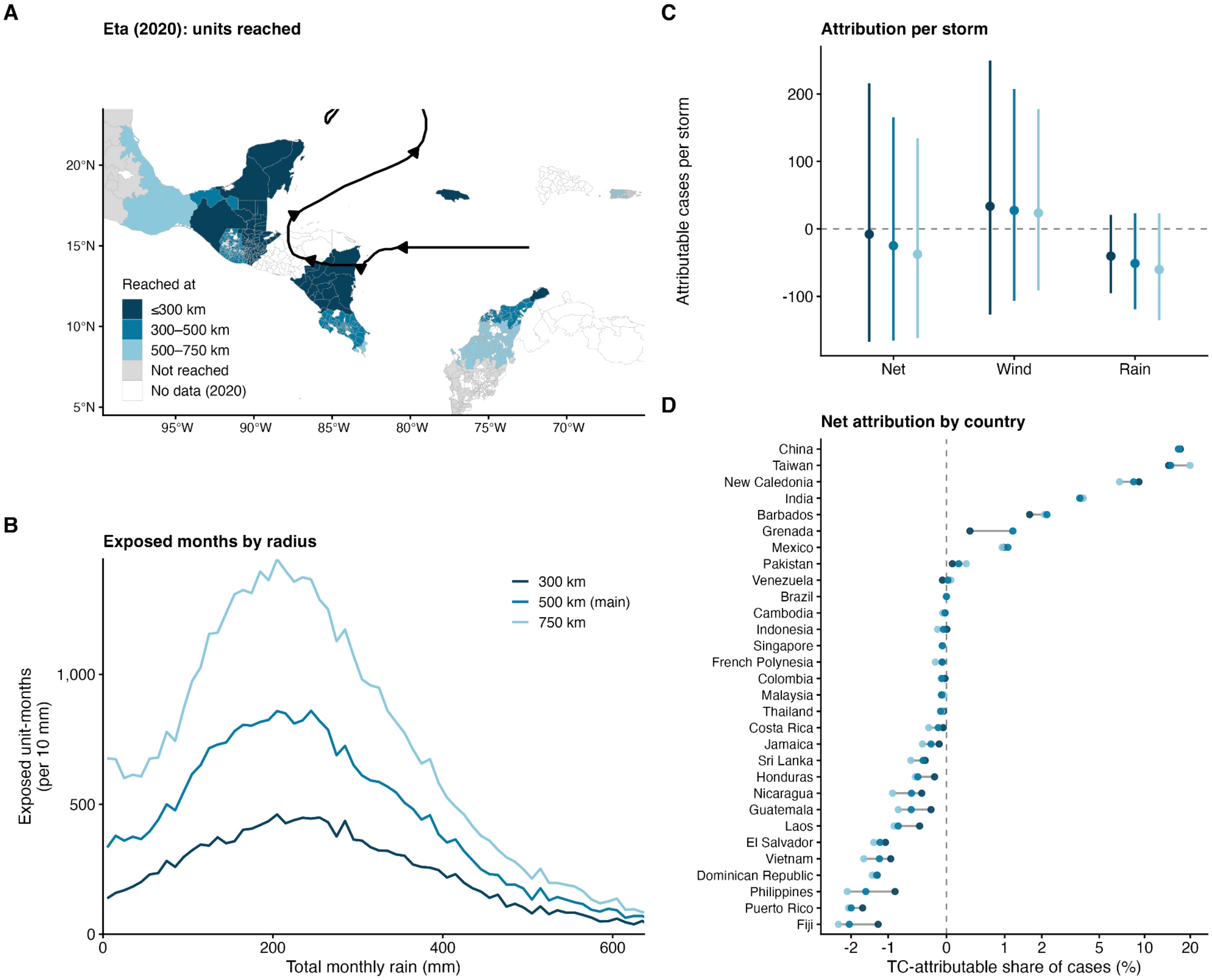


**Fig. S19. Sensitivity of results to different radii used to define cyclone exposed units.** The main model uses total monthly rain, which does not depend on the radius since the estimation sample and fitted response curves are the same under every radius. Changing the radius (300, 500 (main) or 750 km from the storm track) changes only which unit-months count as cyclone-exposed and how much of their rain is TC-attributable versus background rainfall. **(A)** Example showing units exposed to Hurricane Eta (2020), colored by the smallest radius at which each unit is attributed to the storm. **(B)** Number of cyclone-exposed unit-months by total monthly rain for different radii choices, shown up to the 99th percentile of total rain. As the radius increases, more unit-months are counted as exposed. **(C)** Mean attributable dengue cases per storm with 95% confidence intervals for the net, wind-specific, or rain-specific effects at each radius. Even though a larger radius brings in more exposed units, attribution does not significantly change across different radii choices. **(D)** Net cyclone-attributable cases as a percentage of all observed cases in each country and territory's estimation-sample units, under each radius. Grey segments show the range across radii. Locations are ordered by their value under the main 500 km radius. While there is minor variation in net attribution across radii, no jurisdiction flips signs significantly and most exhibit comparable magnitudes of net attributable cases. The locations with the largest differences in attributable cases at different radii are Fiji, Philippines, Grenada, and Taiwan.

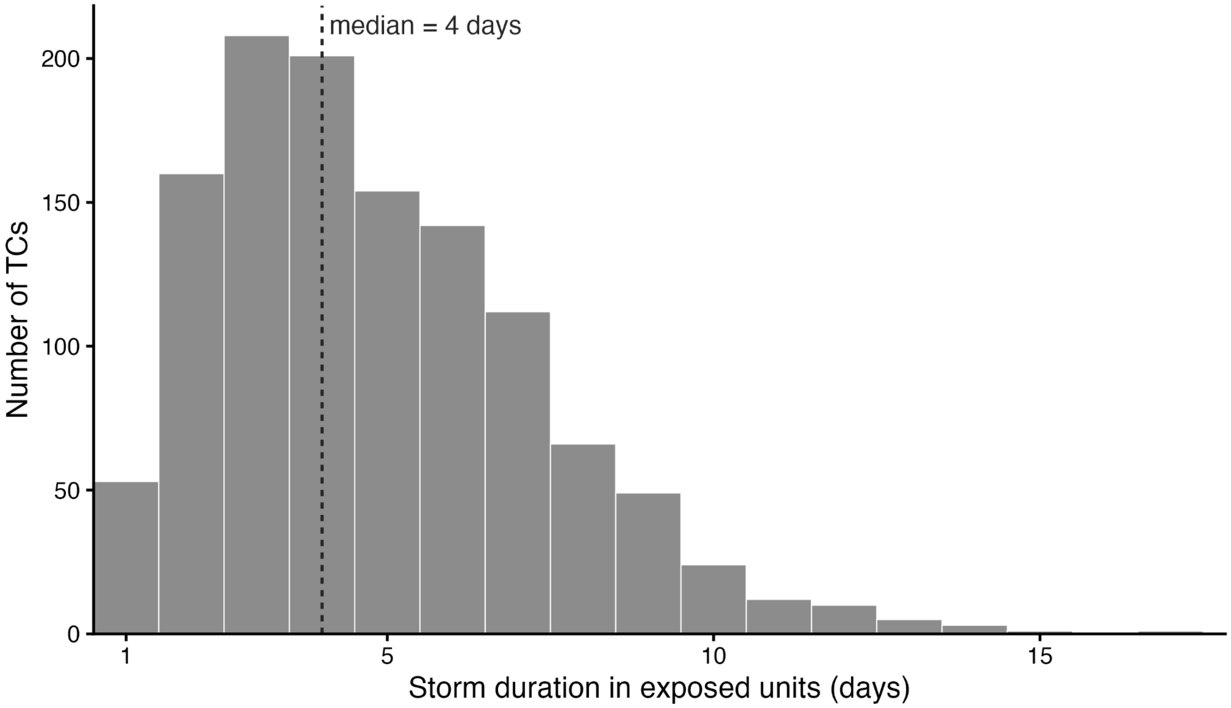


**Fig. S20. Distribution of storm duration in exposed units in our sample.** The median duration of storms in our sample was 4 days.

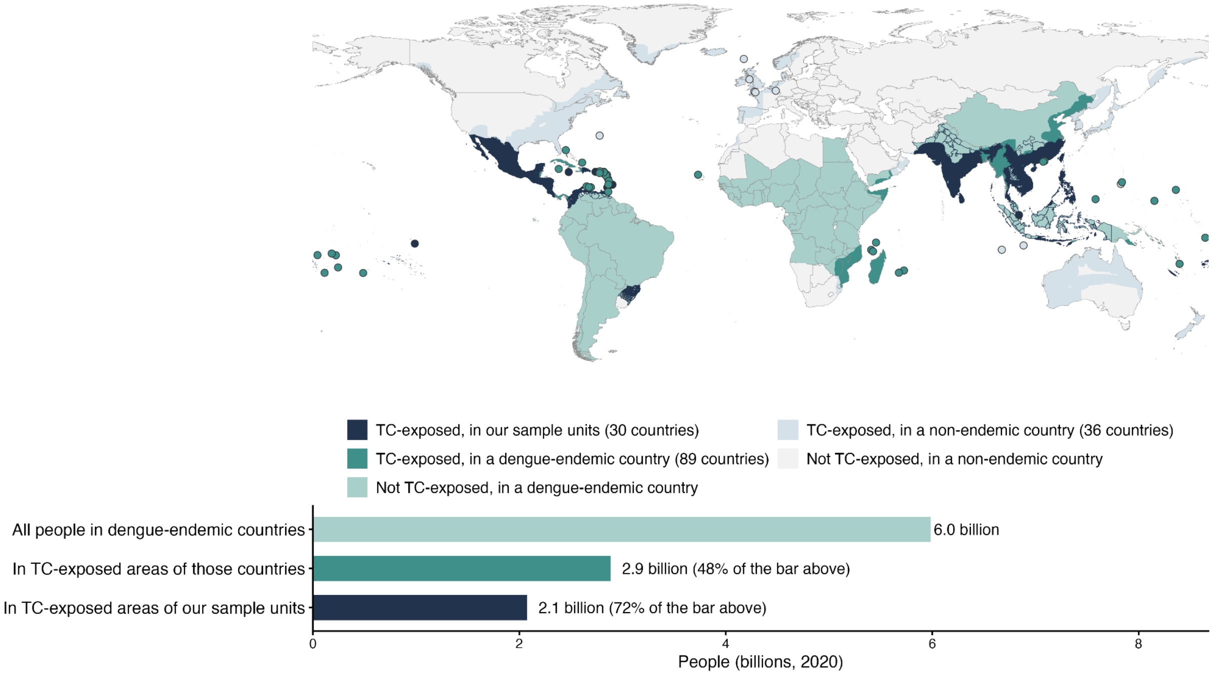



**Fig. S21. Overlap of tropical cyclone exposure and dengue endemicity in our sample.** The map shows the countries and territories that experienced tropical storm-strength winds ($\geq 17.5$ m/s) over land between 1981 and 2022 and mapped at the resolution of the wind speed data (Jing et al., 2024). Only the exposed portions of each country are shaded, and sample units are outlined in black. Of the 125 cyclone exposed countries and territories, 89 are dengue-endemic (using the (*74*) definition), and our sample includes 30 of them (34%). Countries and territories smaller than 15,000 $km^2$ are drawn as points. Bars show population as of 2020. In terms of exposed population, our sample units hold 2.1 billion (72%) of the 2.9 billion people living in TC-exposed grid cells of dengue-endemic countries or territories.

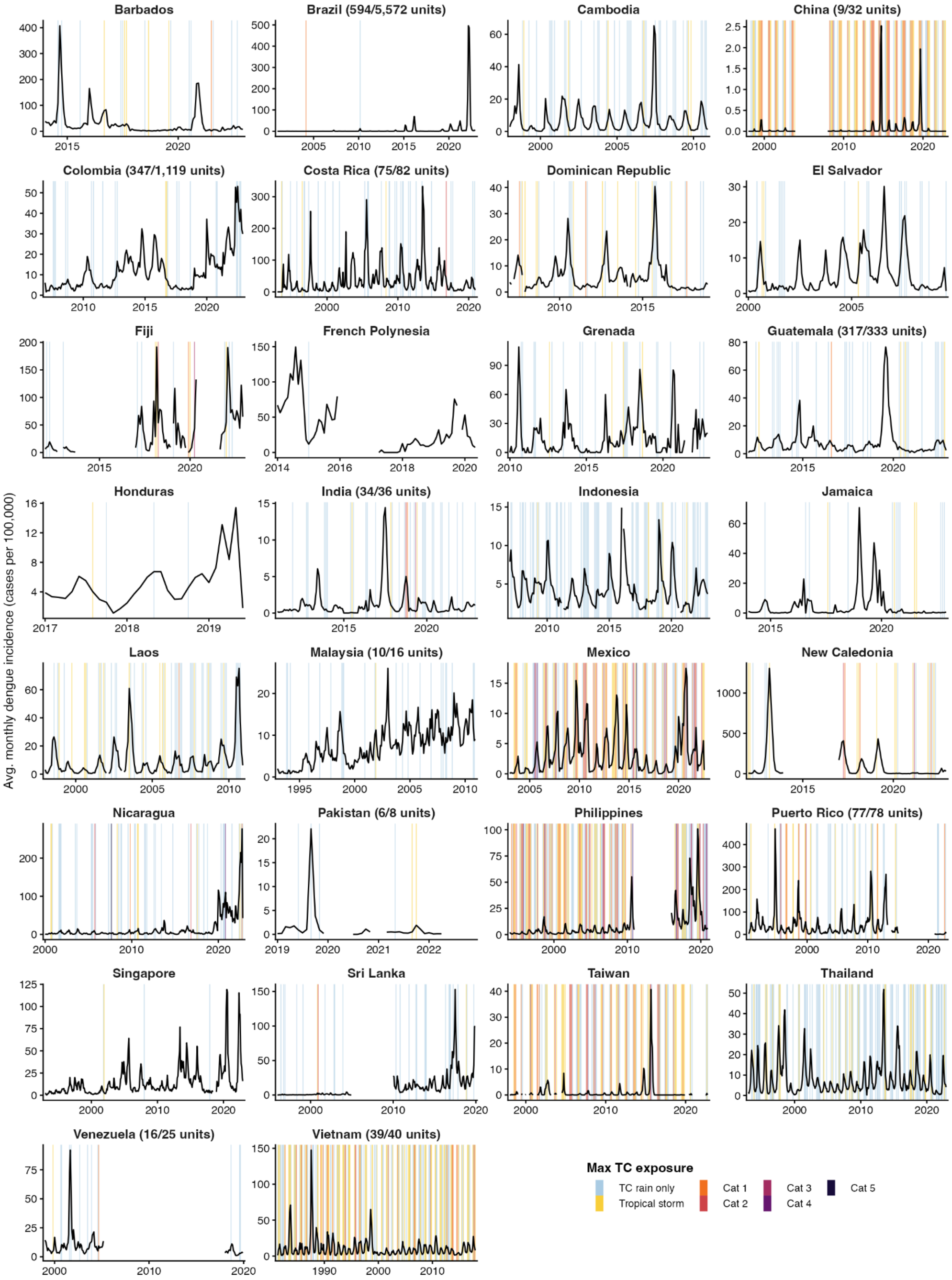


**Fig. S22. Average monthly dengue incidence with cyclone exposures visualized.** Vertical lines indicate timing of cyclone exposure, while colors indicate exposure intensity, ranging from rain-only exposures (where units did not experience maximum wind speeds $\geq 17.5$ m/s, but were within 500 km of a tropical cyclone) to tropical storms, and each named storm category (1-5) from the Saffir-Simpson scale. X- and y-axis scales vary across panels to reflect the country- or territory- specific dengue time series. Fractions of units represent how many units within that country or territory out of all units at the same administrative level were included in the analysis, based on our inclusion criteria. If no fraction is indicated, the entire country or territory was included (see **SI Methods**).

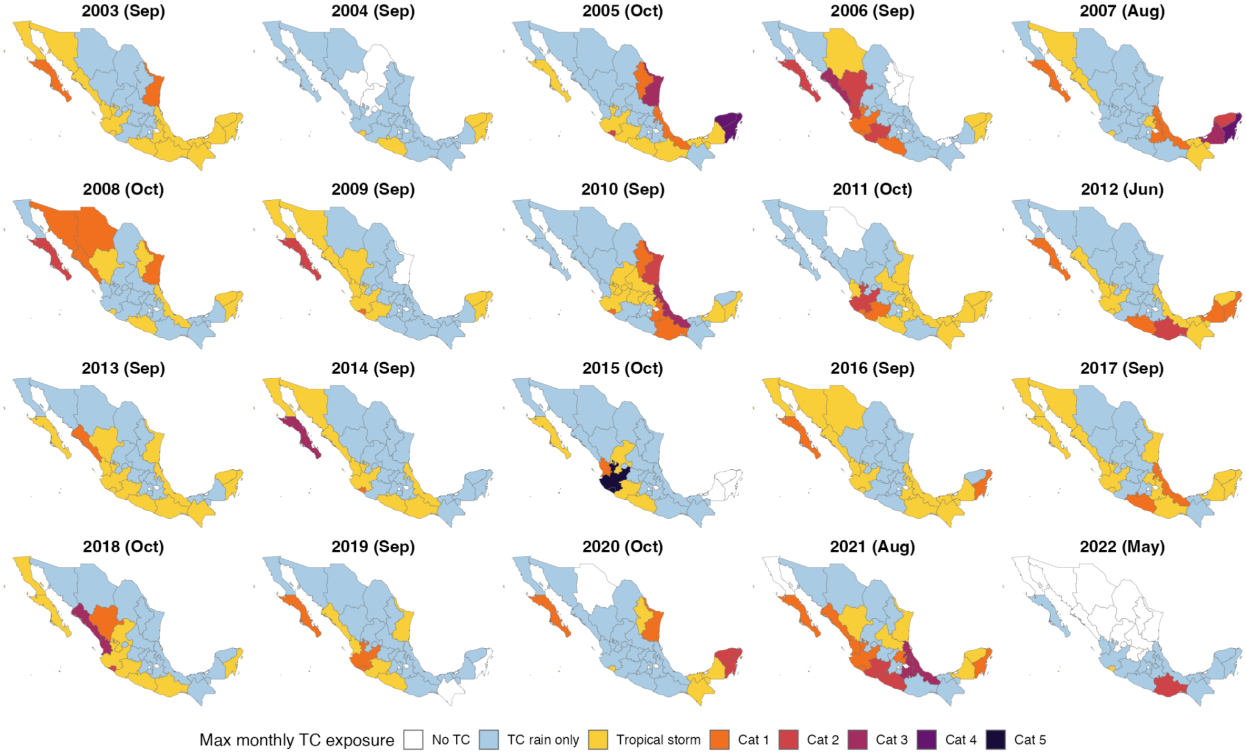


**Fig. S23. Mexico as an example of how cyclone exposure varies in timing, location, and intensity.** Each panel shows cyclone exposure in one sample year for Mexico (2003–2022), with each of Mexico's 32 states shaded by its exposure (either highest monthly maximum wind speed or rain-only exposure). The month in parentheses is the month in which any state recorded that year's highest monthly maximum wind speed. Our main model leverages the variation in where, when, and how strongly units are exposed to estimate the dengue response to TC wind and total rainfall.

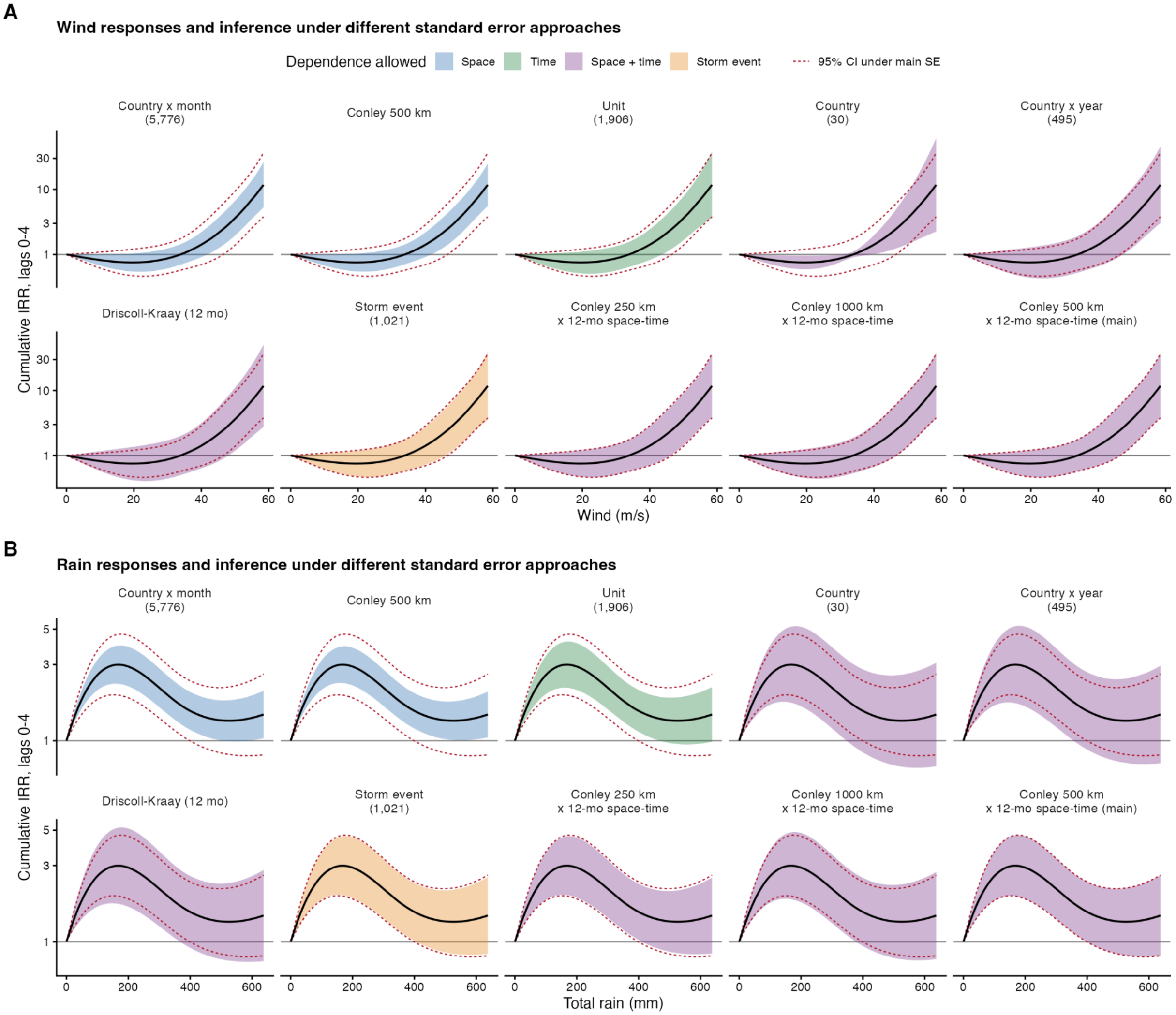


**Fig. S24. Alternative clustering schemes for standard error estimation**. Model errors are likely correlated in space and within a unit over time because nearby units share storm exposure, weather and environmental suitability for dengue transmission, and although unit-by-calendar-month fixed effects remove each unit's typical seasonal cycle, outbreaks, and wet or dry spells persist for several months. Our main estimates use space-time Conley standard errors (500 km, 12-month window), which account for both temporal and spatial correlation in the residuals. Confidence intervals on the wind and rain responses are similar across 9 alternative variance estimators, including: clustering by country, country-year, country-month, unit and storm event, space-time Conley at 250 and 1000 km, and Driscoll-Kraay.

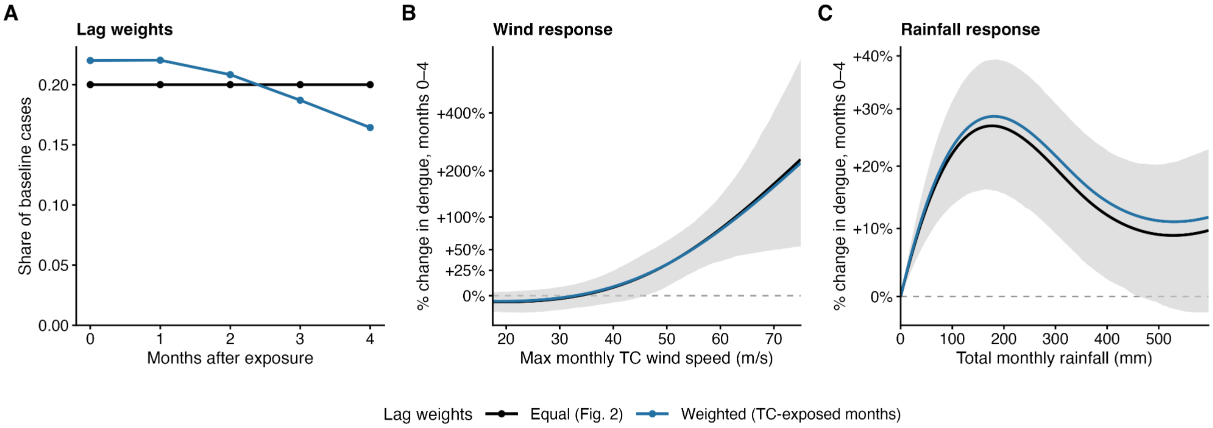


**Fig. S25. Constant versus baseline incidence weighting of lag-specific estimates.** **(A)** Weights applied to the lag-specific IRRs when averaging over months 0–4 after exposure. Equal weights (black; used in **Fig. 2**) correspond to a constant baseline incidence across the window. Baseline weights (blue) give each lag its share of baseline cases in the five months following the storm. Colors apply to all panels. Baseline cases are model-predicted cases with wind and rainfall exposure set to zero. **(B)** Percent change in dengue cases over months 0–4 as a function of maximum monthly TC wind speed or **(C)** total monthly rainfall under each weighting scheme. Shading shows 95% confidence intervals for the equal-weight curves. Both weighting schemes give nearly identical curves.

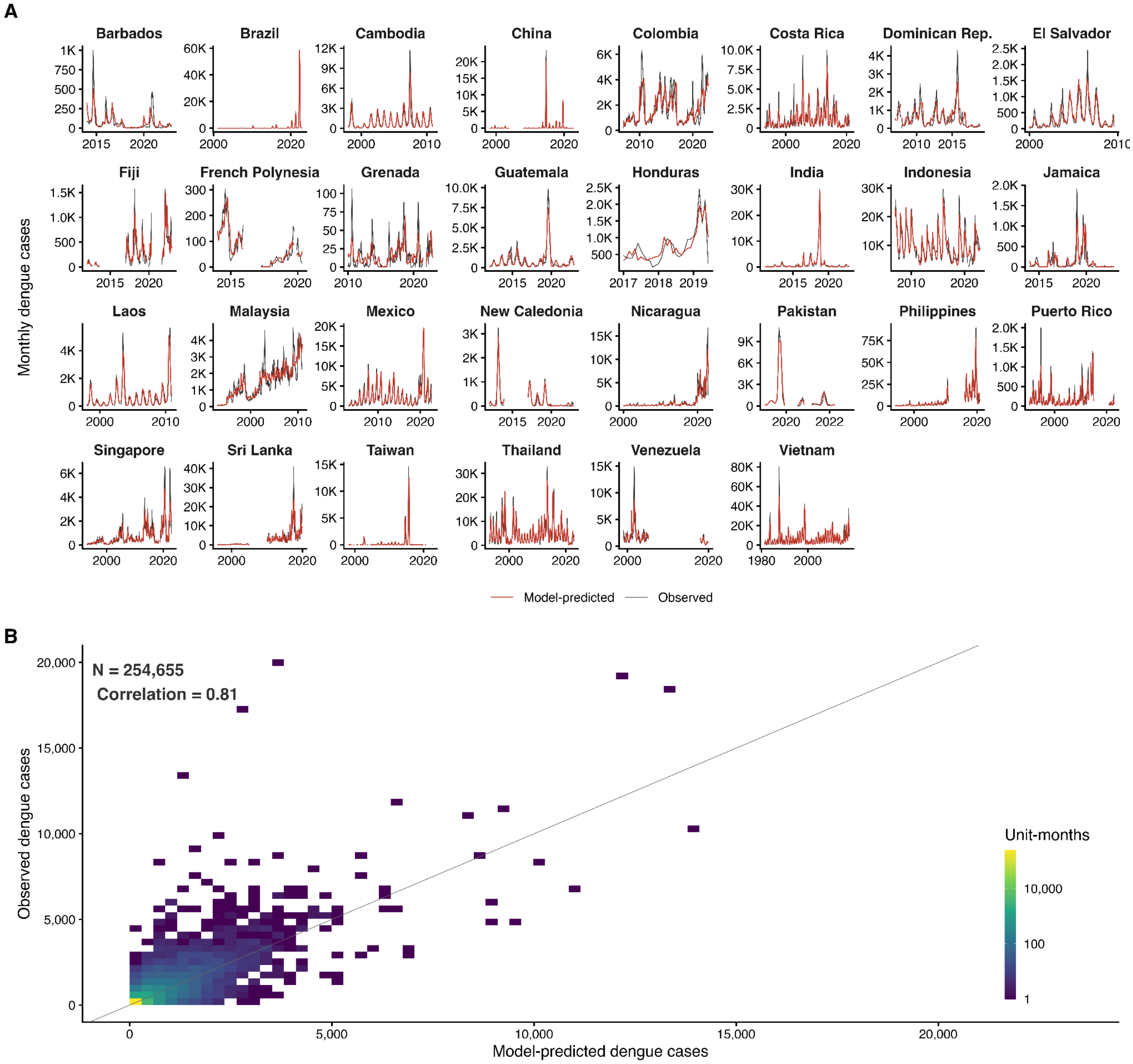


**Fig. S26**. **Model fit to observed dengue cases.** **(A)** Observed (black) and model-predicted (red) monthly dengue cases for each of the 30 countries or territories. Countries are ordered alphabetically, and both axes vary by country. Gaps in the time series mark months with no reported case data. **(B)** Observed versus model-predicted dengue cases for all unit-months in the estimation sample. Each square represents a range of observed and predicted case counts, colored by the number of unit-months that fall within it (log scale). The grey line marks perfect agreement (1:1). Predictions are fitted values from the main model evaluated at each unit-month's observed exposure. The Pearson correlation between observed and predicted cases is 0.81. The x-axis is truncated at 20,000 cases (two unit-months are excluded from the plot, but included in the correlation).

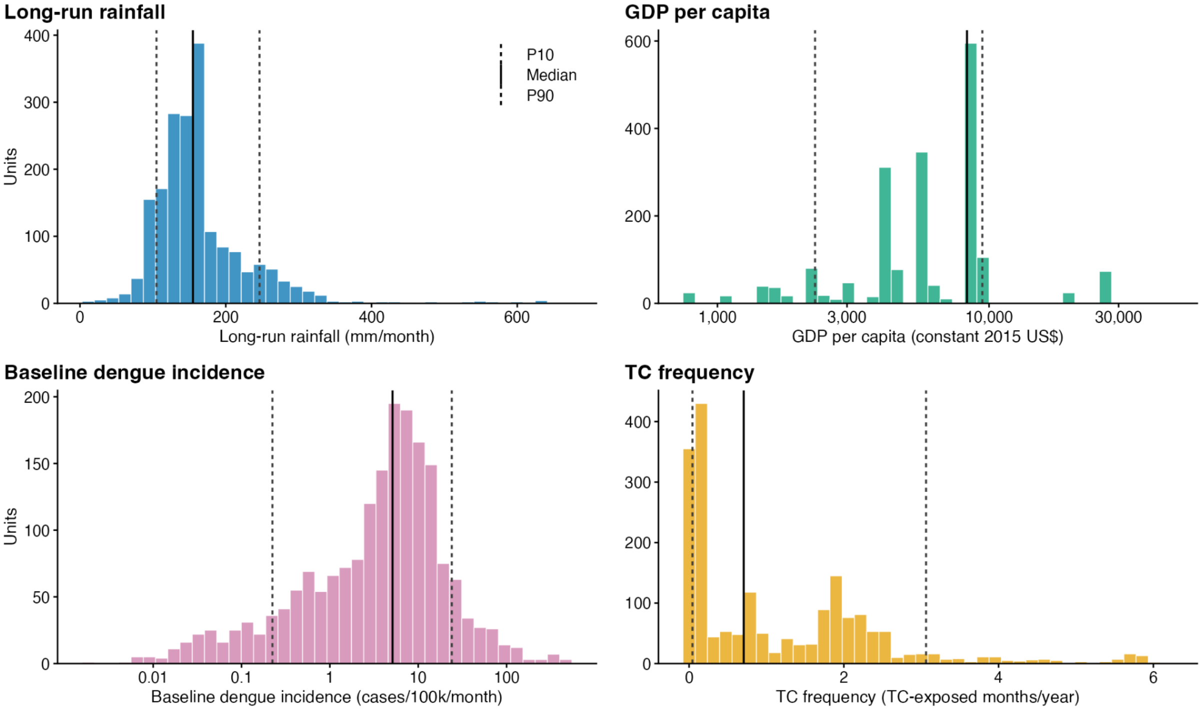


**Fig. S27. Distribution of moderators used in heterogeneity analysis.** Histograms show values across the 1,887 administrative units in the joint moderator model's estimation sample, including long-run rainfall, GDP per capita, baseline incidence, and TC frequency (see SI Methods). Solid vertical lines mark the median, while dashed vertical lines mark the 10th and 90th percentiles, which are computed across unit-months in the estimation sample. These percentiles are used to evaluate the response curves in **Fig S11**.

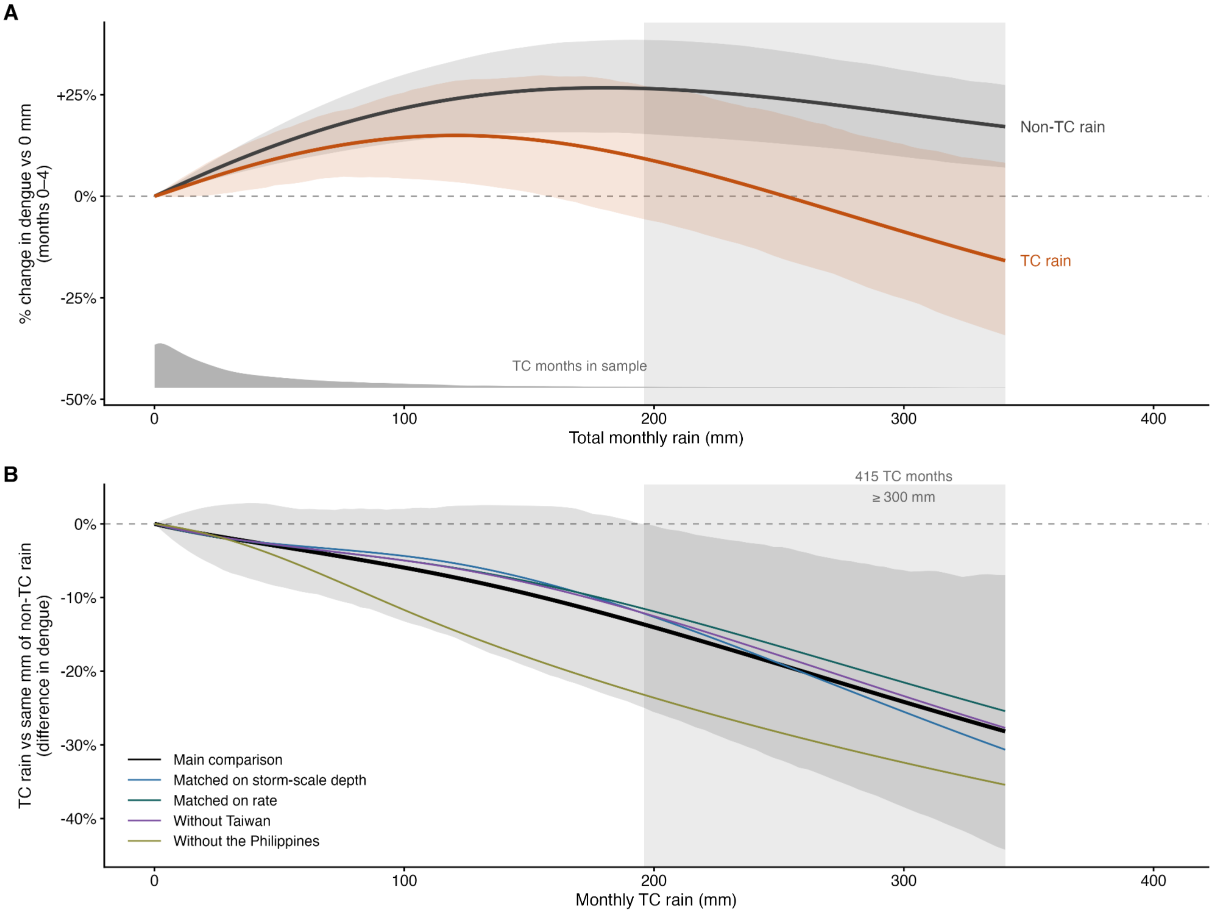


**Fig. S28. Overlapping effects of TC rain and non-TC rain on dengue for most rainfall amounts.** **(A)** Percent change (%) in dengue cases over months 0–4 as a function of total monthly rainfall (relative to 0 mm), when that rainfall arrives as non-TC rain (grey) or as TC rain (orange). Curves come from the main model with an added TC-rain crossbasis, which separates the response to TC rain from the response to the same total amount of non-TC rain. Shading shows 95% confidence intervals using space-time Conley standard errors (500 km × 12 months). The grey density along the bottom shows the distribution of monthly TC rain across TC-exposed unit-months in the fitted sample. In both panels, light grey shading marks the rainfall amounts where the difference between the TC rain and non-TC rain responses is significant. **(B)** Relative difference in the dengue response between TC rain and the same amount of non-TC rain across monthly TC rainfall amounts. The thick black line and grey ribbon show the main comparison from **A** with its 95% confidence interval. Additional lines repeat the comparison after controlling for how rain was delivered (peak 3-day rainfall, rainfall intensity) or after dropping Taiwan or the Philippines (which together account for 70% of TC months that have 300+ mm of TC rain). The responses to TC and non-TC rain are statistically indistinguishable below ~200 mm of monthly TC rain in every comparison except the one that drops the Philippines, where the curves diverge significantly at ~70 mm. Only 4% of TC months exceed 200 mm of monthly TC rain, so the divergence at high TC rainfall rests on a small set of exposures.

| Country / Territory | Admin. level | Included administrative units (% of total) | First year in sample | Last year in sample | Total duration (years) | Number of storms |
| --- | --- | --- | --- | --- | --- | --- |
| Barbados | ADM0 | 1 (100%) | 2014 | 2022 | 9 | 24 |
| Brazil | ADM2 | 594 (11%) | 2001 | 2022 | 22 | 2 |
| Cambodia | ADM1 | 24 (100%) | 1998 | 2010 | 13 | 52 |
| Colombia | ADM2 | 347 (31%) | 2006 | 2022 | 17 | 25 |
| Costa Rica | ADM2 | 75 (91%) | 1993 | 2020 | 28 | 38 |
| Dominican Republic | ADM1 | 32 (100%) | 2007 | 2018 | 12 | 36 |
| El Salvador | ADM1 | 14 (100%) | 2000 | 2009 | 10 | 21 |
| Fiji | ADM0 | 1 (100%) | 2012 | 2022 | 8* | 21 |
| French Polynesia | ADM0 | 1 (100%) | 2014 | 2020 | 6* | 1 |
| Grenada | ADM0 | 1 (100%) | 2010 | 2022 | 13 | 31 |
| Guatemala | ADM2 | 317 (95%) | 2012 | 2022 | 11 | 50 |
| Honduras | ADM1 | 18 (100%) | 2017 | 2019 | 3 | 9 |
| India | ADM1 | 34 (94%) | 2011 | 2022 | 12 | 36 |
| Indonesia | ADM1 | 33 (100%) | 2007 | 2022 | 16 | 88 |
| Jamaica | ADM0 | 1 (100%) | 2014 | 2022 | 9 | 20 |
| Laos | ADM1 | 17 (100%) | 1998 | 2010 | 13 | 68 |
| Mainland China | ADM1 | 9 (28%) | 1998 | 2022 | 21* | 275 |
| Malaysia | ADM1 | 10 (62%) | 1993 | 2010 | 18 | 32 |
| Mexico | ADM1 | 32 (100%) | 2003 | 2022 | 20 | 359 |
| New Caledonia | ADM0 | 1 (100%) | 2012 | 2022 | 8* | 25 |
| Nicaragua | ADM1 | 17 (100%) | 2000 | 2022 | 23 | 72 |
| Pakistan | ADM1 | 6 (75%) | 2019 | 2022 | 4 | 6 |
| Philippines | ADM1 | 80 (100%) | 1994 | 2020 | 22* | 300 |
| Puerto Rico | ADM2 | 77 (99%) | 1990 | 2022 | 28* | 68 |
| Singapore | ADM0 | 1 (100%) | 1993 | 2022 | 30 | 4 |
| Sri Lanka | ADM1 | 9 (100%) | 1996 | 2019 | 19* | 30 |
| Taiwan | ADM2 | 22 (100%) | 1998 | 2022 | 24* | 253 |
| Thailand | ADM1 | 77 (100%) | 1993 | 2022 | 30 | 183 |
| Venezuela | ADM1 | 16 (64%) | 1999 | 2019 | 9* | 20 |
| Vietnam | ADM1 | 39 (98%) | 1981 | 2017 | 37 | 305 |
| **Total** | | **1,906** | | | | **1,204** |

**Table S1. Description of our sample.** For each country or territory, the table summarizes the spatial resolution of dengue surveillance, the number of included administrative units, the period and total duration of overlapping dengue and cyclone data, and the number of cyclone exposures. In the total duration column, an asterisk (*) indicates an interrupted time series with gaps in surveillance coverage between the first and last recorded years.

| **Saffir–Simpson hurricane scale** | **1-minute maximum sustained winds** | **Types of typical damage due to exposure** |
| --- | --- | --- |
| Tropical Storm | 17.5 to <33 m/s<br>(39-73 mph) | ***-*** |
| 1 | 33 to <43 m/s<br>(74-95 mph) | ***Some damage:*** No significant damage to well-constructed permanent structures, but damage to roofs and gutters. Trees toppled and/or branches blown off. Coastal flooding. Extensive damage to power lines and poles, with power outages lasting a few to several days. |
| 2 | 43 to <50 m/s<br>(96-110 mph) | ***Extensive damage:*** Major roof and siding damage to well-constructed structures. Many shallowly rooted trees snapped or uprooted, blocking roads. Near-total power loss with outages lasting several days to weeks. |
| 3 | 50 to <59 m/s<br>(111-129 mph) | ***Devastating damage:*** Major roof damage to well-constructed structures, including loss of roof decking. Many trees snapped or uprooted, blocking roads. Electricity and water are unavailable for several days to weeks. |
| 4 | 59 to <70 m/s<br>(130-156 mph) | ***Catastrophic damage:*** Loss of most of the roof and some exterior walls of well-constructed structures. Most trees snapped or uprooted and power poles downed, isolating residential areas. Power outages lasting weeks to months; affected areas uninhabitable for weeks or months. |
| 5 | ≥70 m/s<br>(≥157 mph) | ***Catastrophic damage:*** A high percentage of framed homes destroyed, with total roof failure and wall collapse. Fallen trees and power poles isolating residential areas. Power outages lasting weeks to months; affected areas uninhabitable for weeks or months. |

**Table S2. Expected infrastructure damage from exposure to different cyclone wind speeds, adapted from NOAA 2018 “Saffir-Simpson Hurricane Wind Scale.”**

| Storm Category | Wind range (m/s) | Evaluated at the median wind speed in each category (m/s) | Number of exposed unit-months | Number of storms driving exposure | % change dengue incidence over 0-4 months post-storm (95% CI) | Lag that dengue incidence peaked (months) |
| --- | --- | --- | --- | --- | --- | --- |
| Tropical storm | 17.5–33 | 22.4 | 3,497 | 517 | −5 (−14, 4) | 0 |
| Category 1 | 33–43 | 37.2 | 779 | 190 | 4 (−8, 18) | 2 |
| Category 2 | 43–50 | 45.3 | 245 | 75 | 18 (−1, 43) | 2 |
| Category 3 | 50–58 | 52.5 | 91 | 33 | 41 (16, 75) | 2 |
| Category 4+ | ≥58 | 62.4 | 27 | 14 | 97 (40, 178) | 2 |

**Table S3. Percent change in dengue incidence by TC wind category.** Percent change in dengue over lags 0–4 at the median wind speed within each category, relative to no wind and holding rain constant.

| Background rain (percentile of TC months) | % change dengue incidence (95% CI) with no TC rain | % change dengue incidence (95% CI) with median TC rain (+19 mm) | % change dengue incidence (95% CI) with P75 TC rain (+ 54 mm) | % change dengue incidence (95% CI) with P90 TC rain (+ 113 mm) |
| --- | --- | --- | --- | --- |
| 47 mm (P10) | 12.5 (7.9, 17.4) | 16.5 (10.3, 23.1) | 22.3 (13.7, 31.7) | 26.8 (16.1, 38.8) |
| 117 mm (P25) | 24.1 (14.7, 34.4) | 25.6 (15.6, 36.8) | 26.9 (16.1, 39.2) | 25.2 (14.0, 37.5) |
| 200 mm (P50) | 26.6 (15.5, 39.0) | 25.9 (14.7, 38.2) | 23.6 (12.7, 35.6) | 18.5 (8.3, 29.7) |
| 297 mm (P75) | 20.0 (9.5, 31.3) | 18.3 (8.1, 29.5) | 15.3 (5.3, 26.1) | 11.6 (2.1, 22.1) |
| 400 mm (P90) | 12.1 (2.5, 22.7) | 11.2 (1.7, 21.7) | 9.9 (0.2, 20.6) | 9.0 (−1.3, 20.4) |

**Table S4. Percent change in dengue by monthly rainfall.** Rows give different background rainfall amounts at percentiles of TC-exposed unit-months. The first column gives the effect when no storm hits, which is the case when total rainfall equals background rainfall. The remaining columns add TC-attributable rainfall at percentiles of observed storm rain, so total rainfall equals background plus TC-attributable rain. Reading across a row shows how increasing amounts of storm rain affect dengue under each background rain condition, where the rows move from driest month at the top to wettest at the bottom.
